# Evaluating Multisystem Subtypes in Bipolar I Disorder: Evidence from Peripheral Biological and Psychological-Cognitive Measures

**DOI:** 10.64898/2026.12.17.26370805

**Authors:** Brittany Wolff, Fernando S. Goes, Balwinder Singh, Kelly A. Ryan, Lisa T. Eyler, Katherine Narr, Jess G. Fiedorowicz, Michael Gitlin, Artemis Zavaliangos-Petropulu, Fernando Echegaray, Caitlin E. Millett, David J. Miklowitz, Jennifer L. Kruse, the BD^²^ Integrated Network Consortium Members

## Abstract

**Background:** Multisystem subtyping in bipolar disorder assumes that selected biological and psychological-cognitive measures identify distinct groups and reflect related dimensions. We expected distinct subgroups but weakly related dimensions, and for poorer childhood adjustment to relate more to psychological-cognitive than biological measures.

**Methods:** Participants were 615 predominantly euthymic adults with bipolar I disorder (mean age 41.2; 62.9% female) from the BD^2^ Integrated Network. Latent profile analysis was used to examine eight indicators: five biological measures (inflammation, insulin regulation, adiposity, lipoprotein metabolism, thyroid function) and three psychological-cognitive measures (perceived stress, sleep quality, cognitive dispersion). We examined correlations of two study-defined composite scores (psychological-cognitive, biological) with mood symptoms, psychosocial functioning, IQ, and childhood adjustment and whether they were jointly or discordantly elevated.

**Results:** The two composites were weakly correlated (r = .07). Mood symptoms and functional impairment were more strongly associated with the psychological-cognitive composite (β = 0.25 to 0.48, p < .001) than the biological composite (−0.09 to 0.08). Lower IQ was associated only with cognitive dispersion. Poorer childhood adjustment was associated with joint elevation of both composites (slope = 0.29, q < .001). A subgroup with poorer sleep quality and higher perceived stress (21.9%) did not persist after skew correction.

**Limitations:** Cross-sectional design, retrospective childhood ratings, single-visit biomarkers, and a predominantly euthymic sample limit inference and generalizability.

**Conclusions:** The selected indicators did not identify robust multisystem subtypes. Perceived stress and sleep quality were more closely associated with concurrent mood symptoms and impairment than the selected biological indicators. Apparent subtypes may be differences of degree, not kind.

## Introduction

Bipolar I disorder (BD-I) varies widely in clinical presentation, cognition, and course among individuals who share the diagnosis (Coombes et al., 2020). Conventional clinical subtypes capture only part of this variation (Clementz et al., 2024). Genetic studies have identified liabilities associated with clinical features and subtype differences in heritability (Coombes et al., 2020; McGrouther et al., 2025), while neurocognitive studies have identified subgroups ranging from preserved to globally impaired functioning (Burdick et al., 2014; Frías et al., 2017). Inflammatory and immunometabolic abnormalities are also associated with clinical severity, cognition, and neural alterations (Long et al., 2024). Heterogeneity is therefore well established across domains. How these domains relate within the same individuals is not.

Precision psychiatry has approached this problem by identifying subgroups of patients who share biological or clinical characteristics. The Bipolar-Schizophrenia Network on Intermediate Phenotypes (B-SNIP), for example, identified replicable psychosis biotypes (Clementz et al., 2022), and subgroups within bipolar disorder have been reported for cognition, circadian functioning, and combined immune and cognitive profiles (Burdick et al., 2014; Gonzalez et al., 2022; Sæther et al., 2023). Yet the subgroups identified depend on the measures used to define them (Pan et al., 2026), and most studies examine only one or two domains. Defining subgroups across complementary biological and psychological systems at once (hereafter, multisystem subgrouping) offers a broader test but rests on two premises that are rarely examined directly.

The first premise is that heterogeneity forms discrete groups rather than continuous variation. Clustering and mixture methods can partition data even when distinct populations do not exist. Taxometric studies have generally favored continuous models across psychiatric phenotypes (Haslam et al., 2020), including mood symptoms in bipolar disorder (Prisciandaro and Tolliver, 2015). In simulations, a single skewed population was routinely best described by multiple classes (Bauer and Curran, 2003; Guerra-Peña and Steinley, 2016). Whether apparent subgroups withstand such checks has rarely been tested in multisystem data in bipolar disorder.

The second premise is that biological and psychological-cognitive disturbances reflect a common underlying burden, such that patients high in one are also high in the other. Inflammatory and metabolic abnormalities, including insulin dysregulation, adiposity, and atherogenic lipids, are associated with severity, treatment response, and cognition (Kemp et al., 2010; Long et al., 2024; Vancampfort et al., 2013), and thyroid function is relevant given its sensitivity to lithium (Chan et al., 2025). Perceived stress, sleep disturbance, and cognitive dispersion (the unevenness of performance across cognitive domains, which indexes cognitive organization independently of overall ability) are likewise linked to clinical outcomes (Cohen et al., 2004; Depp et al., 2012; Tonon et al., 2024). Yet inflammatory markers explain limited individual variation in cognitive performance (Morrens et al., 2022), and evidence linking stress and sleep with inflammatory or metabolic measures comes largely from general population samples (Jurgens et al., 2023; Yin et al., 2023). Whether biological burden (abnormality across the above measures) and psychological-cognitive burden (higher stress, poorer sleep, and more uneven cognition) vary together within individuals with BD-I remains unclear.

Frangou (2019) proposed that vulnerability, illness expression, and adaptation in bipolar disorder may be partly separable, raising the possibility that biological and psychological-cognitive measures may not vary together. If they diverge, symptoms and functioning may relate differently to their combined magnitude (concordance) and to their relative balance (discordance). Response surface analysis distinguishes these associations without relying on difference scores (Edwards and Parry, 1993; Humberg et al., 2019). Examining these relationships may help clarify whether the selected biological and psychological-cognitive measures capture overlapping or complementary aspects of functioning.

If the two systems are partly separable, their developmental antecedents may also differ. Premorbid adjustment, encompassing sociability, peer relationships, and school functioning before illness onset, varies widely in bipolar disorder and predicts later clinical and functional outcomes (Chan et al., 2019; Gade et al., 2015; Haim et al., 2006). As an index of early psychosocial and academic functioning, it might be expected to relate more closely to adult psychological-cognitive than biological burden. These relationships have not been examined.

The present study examined these premises using baseline data from the Breakthrough Discoveries for Thriving with Bipolar Disorder (BD^2^) Integrated Network, a prospective, multisite North American cohort (Baxi et al., 2025). We selected eight indicators a priori to sample complementary processes implicated in bipolar disorder: five biological measures (high-sensitivity C-reactive protein [hs-CRP], fasting insulin, body mass index [BMI], apolipoprotein B [ApoB], and thyroid-stimulating hormone [TSH]) and three psychological-cognitive measures (perceived stress assessed using the Perceived Stress Scale [Cohen et al., 1983], sleep quality assessed using the Pittsburgh Sleep Quality Index [Buysse et al., 1989], and cognitive dispersion). These indicators were not intended to comprehensively represent biological or psychological-cognitive systems, and their grouping reflects measurement level rather than presumed differences in underlying mechanisms.

Our first aim was to examine whether the selected measures identified distinct patient subgroups or reflected continuous variation, and whether biological and psychological-cognitive burden varied together within individuals. Distinct subgroups were hypothesized (H1a), while the two forms of burden were expected to diverge (H1b). If robust subgroups emerged, exploratory analyses would test whether the two systems were more closely related in some subgroups than in others (H1c).

Our second aim was to examine whether combined burden (concordance) and the balance between systems (discordance) were associated with childhood premorbid adjustment, current symptoms, functioning, and IQ. Poorer childhood adjustment was hypothesized to accompany disproportionately greater psychological-cognitive than biological burden (H2a). Greater combined burden was expected to accompany more severe symptoms, greater functional impairment, and lower IQ, with the two forms of burden showing different associations with these outcomes (H2b).

## Methods

### Participants

Participants were 615 adults with bipolar I disorder, confirmed by the Structured Clinical Interview for DSM-5, Research Version (SCID-5-RV), from the inaugural data release of the BD^2^ Integrated Network, a six-site North American longitudinal cohort (Baxi et al., 2025; Table 1). Baseline assessment spanned two sessions a median of 18 days apart (IQR 8 to 35), with diagnosis, symptom ratings, and childhood adjustment assessed at the first and stress, sleep, cognition, functioning, blood, and BMI at the second.

**Table 1.**
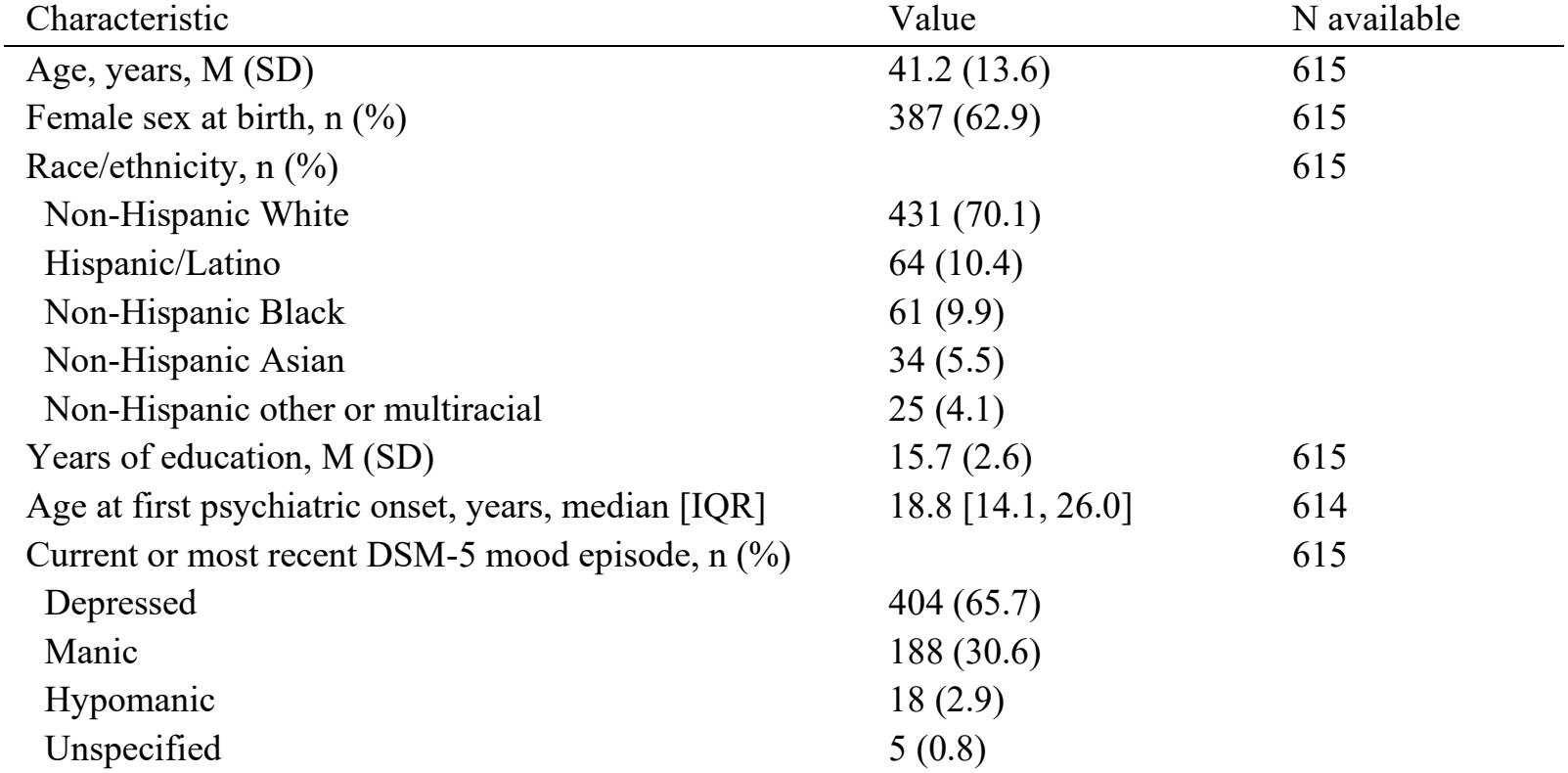
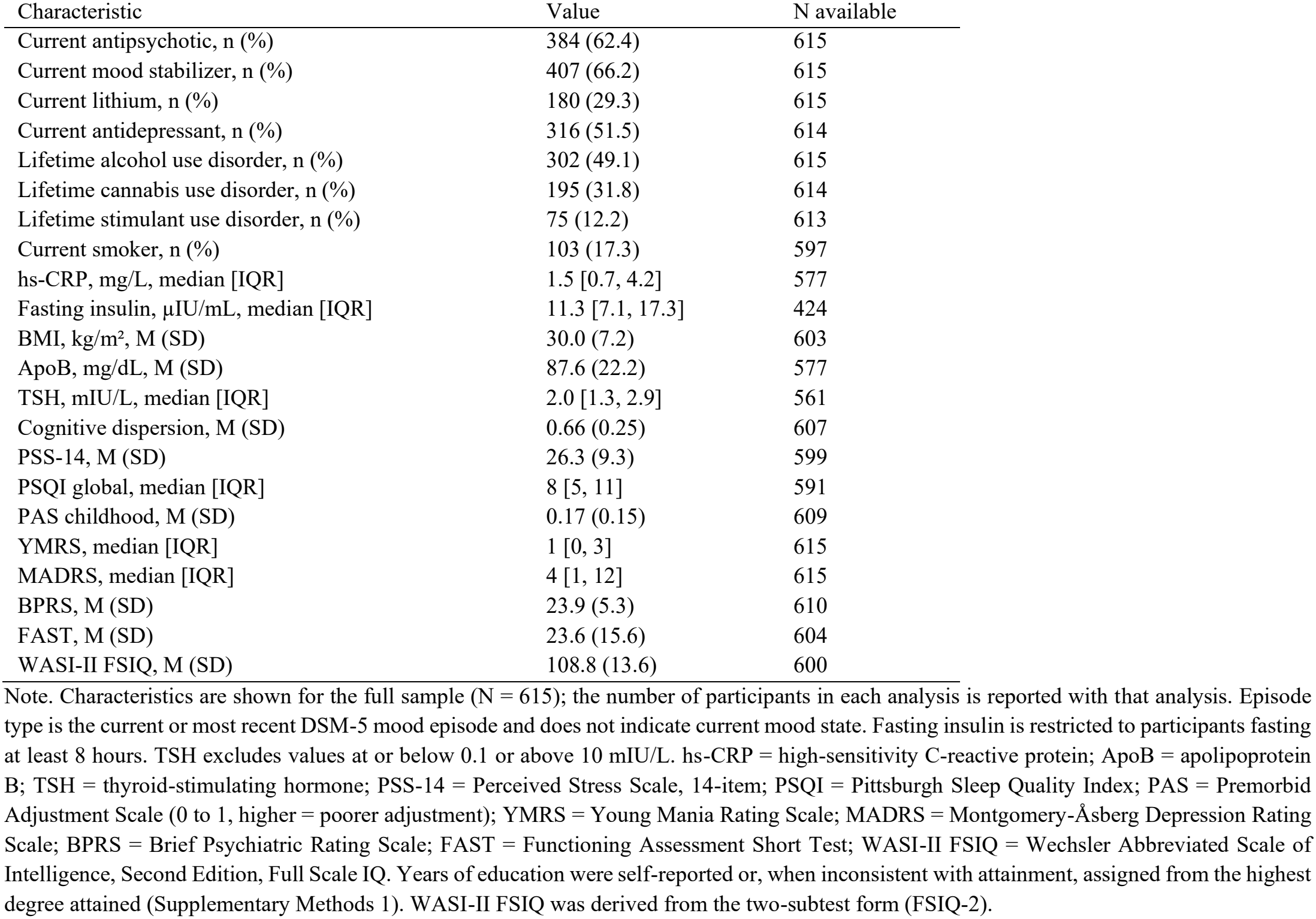
Sample characteristics.

### Measures and Analytic Roles

Eight measures, hereafter indicators, were selected a priori to test multisystem structure, by screening candidates for redundancy, distribution, and missingness without reference to any outcome (Pan et al., 2026; Supplementary Table S1). The five biological indicators comprised blood-based measures and BMI: hs-CRP (inflammation), fasting insulin (insulin regulation), BMI (adiposity), ApoB (atherogenic lipids), and TSH (thyroid-axis regulation). The three psychological-cognitive indicators were perceived stress (14-item Perceived Stress Scale, PSS-14; Cohen et al., 1983), sleep disturbance (Pittsburgh Sleep Quality Index global score, PSQI; Buysse et al., 1989), and cognitive dispersion, the within-person standard deviation across six cognitive domains (processing speed, attention/vigilance, working memory, verbal learning, visual learning, executive functioning) standardized within the sample (Supplementary Methods 1). Mean performance across domains (global cognition) was a prespecified alternative to dispersion.

#### Characterization measures

Childhood premorbid adjustment up to age 11 was rated retrospectively using the Premorbid Adjustment Scale (PAS; Cannon-Spoor et al., 1982; range 0 to 1, higher indicating poorer adjustment). Current symptoms were assessed with the clinician-rated Young Mania Rating Scale (YMRS; Young et al., 1978), Montgomery-Åsberg Depression Rating Scale (MADRS; Montgomery and Åsberg, 1979), and Brief Psychiatric Rating Scale (BPRS; Overall and Gorham, 1962), functional impairment with the Functioning Assessment Short Test (FAST; Rosa et al., 2007), and intellectual functioning with Full Scale IQ from the Wechsler Abbreviated Scale of Intelligence-Second Edition (WASI-II).

### Data Preparation

Skewed biological indicators (hs-CRP, insulin, BMI, TSH) were log-transformed, and all indicators were standardized. Non-fasting insulin values and TSH values ≤0.1 or >10 mIU/L were set to missing (Supplementary Methods 2), leaving fasting insulin for 424 participants. Latent profile models used full information maximum likelihood, retaining participants with at least one indicator (n = 614). Response surface models were complete-case analyses (n = 560-572).

### Statistical Analysis

Analyses used Python 3.13 (RRID:SCR_008394) with NumPy (RRID:SCR_008633), SciPy (RRID:SCR_008058), pandas (RRID:SCR_018214), scikit-learn (RRID:SCR_002577), and Matplotlib (RRID:SCR_008624). Latent profile models used custom code validated against established software and simulated data. Code is available (https://doi.org/10.5281/zenodo.24961518; Key Resources Table).

#### Categorical versus dimensional structure (H1a)

Latent profile analysis was used to examine whether participants were better described as distinct subgroups, each with its own average pattern across the eight indicators, or as a single population varying continuously. Models with one to six subgroups, under three assumptions about how indicators covary within subgroups, were compared primarily using the Bayesian Information Criterion (BIC, which balances fit against complexity; lower values indicate a better model; Nylund et al., 2007; Supplementary Methods 3). As skewed indicators can produce spurious subgroups (Bauer and Curran, 2003; Guerra-Peña and Steinley, 2016), model comparison was repeated after rank-based inverse normal transformation of all indicators and of PSQI alone, the most skewed indicator, and, post hoc, after milder transformations and on untransformed data against a single population with skewed sleep scores. H1a required a multiprofile solution to outperform the single-population model on both original and normalized indicators.

#### Cross-system coupling (H1b and H1c)

Biological and psychological-cognitive burden were the means of their available standardized indicators (at least three of five and two of three), re-standardized. The composites were defined by theory, not by factor analysis: their components measure distinct processes that were not expected to form a single factor, and equal weighting avoided deriving weights from the associations being tested. H1b was evaluated by comparing the correlation between composites with correlations among indicators within each system, using bootstrap confidence intervals. H1c, whether coupling differed between subgroups, was to be examined only if a robust subgroup solution was retained.

#### Response surface analysis (H2a and H2b)

Polynomial regression with response surface analysis (RSA) related the two composites jointly to each characterization measure, adjusting for age, sex at birth, and site (Edwards and Parry, 1993; Humberg et al., 2019). RSA separates two questions that a difference score conflates: whether outcomes worsen with greater burden in both systems together (the concordance slope, a1 = bB + bP) and whether outcomes depend on which system predominates (the discordance slope, a3 = bB − bP; negative values indicate a stronger association with psychological-cognitive burden). Curvature (a2, a4) was also tested, confidence intervals used 5,000 bootstrap resamples, and Benjamini-Hochberg correction was applied across the six outcomes (Benjamini and Hochberg, 1995). Childhood adjustment was modeled as an outcome only because the method requires the composites as predictors, with no implication of direction. H2a required a significant negative a3 for childhood adjustment, and H2b required a1 in the hypothesized direction and a significant a3 or a4 for each outcome.

#### Secondary and sensitivity analyses

As prespecified, RSA was repeated with stress-sleep burden and cognitive dispersion separately in place of the psychological-cognitive composite, and individual biological indicators were related to each outcome. To test robustness, sensitivity analyses substituted global cognition for dispersion, excluded hs-CRP >10 mg/L, adjusted for antipsychotic and lithium use, removed the MADRS reduced-sleep item, and used multiple imputation. Post hoc analyses centered indicators within recruitment site, adjusted for metabolic medications, restricted to sessions within 30 days, and excluded participants with onset at or before age 11 or before age 13. Details, covariate analyses, and an exploratory analysis of functioning are in Supplementary Methods 5 and 6.

## Results

### Sample Characteristics

Current symptoms were low on average, with 61.6% of participants euthymic (MADRS and YMRS ≤ 7; Table 1), and indicator availability was lowest for fasting insulin. Median age at first psychiatric onset was 18.8 years; 55 participants (8.9%) reported onset at or before age 11.

### Subgroups Versus Continuous Variation

#### Latent Profile Analysis

Models allowing indicators to correlate fit better than those assuming no correlations (Supplementary Table S2). Among these models, BIC favored two subgroups over one (ΔBIC = 12.8; entropy = .76), whereas less conservative criteria favored progressively more complex solutions. The two-subgroup solution separated a smaller subgroup (21.9%) characterized primarily by greater sleep disturbance (1.39 SD above the sample mean) and perceived stress (0.54 SD) and, to a lesser extent, higher fasting insulin (0.41 SD), with other indicators near the sample average (Figure 1B).

**Figure 1.**
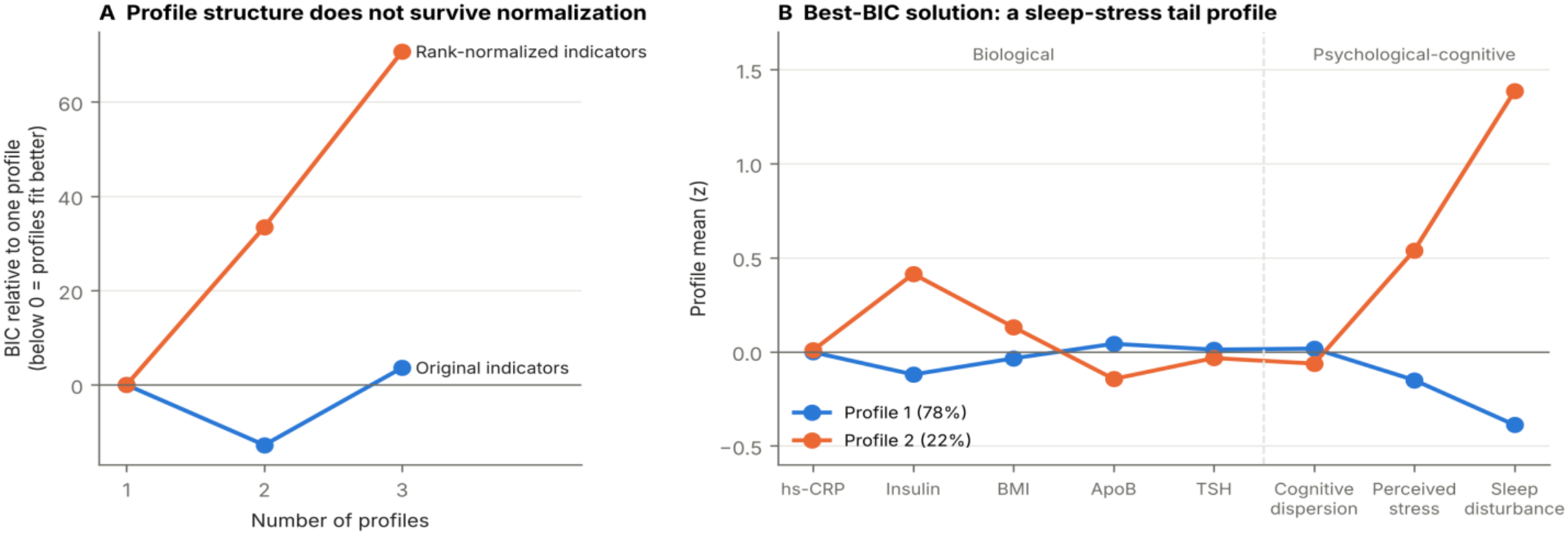
Latent profile structure of multisystem indicators in bipolar I disorder. Note. (A) BIC for one to three profiles relative to the one-profile model, with variances and covariances shared across profiles, estimated on the original indicators and after rank-based inverse normal transformation; values below zero favor additional profiles. Two profiles were preferred on the original indicators, whereas one profile was preferred after normalization. (B) Standardized indicator means for the two-profile solution on the original indicators. The smaller profile (21.9%) was characterized principally by sleep disturbance and perceived stress, the most skewed indicators, and was not supported after normalization. N = 614.

#### Robustness to Skewed Distributions (H1a)

The evidence for two subgroups did not persist once skew was reduced. After rank-based inverse normal transformation of all indicators, a single-population model was strongly favored (Figure 1A). Normalizing sleep scores alone produced the same result, as did three milder transformations (ΔBIC = 6.7 to 7.1 favoring one profile), even though sleep disturbance was only moderately skewed (skewness = 0.59). On untransformed data, a single population with skewed sleep scores fit better than the two-subgroup solution (ΔBIC = 36.8; Supplementary Table S7). Results were unchanged with global cognition replacing dispersion, after excluding hs-CRP above 10 mg/L, and centering indicators within site. Our hypothesis of discrete subgroups (H1a) was therefore not supported.

#### Cross-System Coupling (H1b and H1c)

The correlation between the biological and psychological-cognitive burden composites was r = .07 (95% CI −.01 to .15, n = 572), and the 15 correlations between individual biological and psychological-cognitive indicators ranged from −.05 to .10 (none significant after correction; Supplementary Table S8). Biological indicators correlated more strongly with one another (mean r = .18) than with psychological-cognitive indicators (difference = .11, 95% CI .03 to .20). Stress and sleep were moderately correlated (r = .47), whereas cognitive dispersion was unrelated to both. Coupling remained weak in all sensitivity analyses (r = .06 to .09). Consistent with H1b, which predicted that biological and psychological-cognitive burden would diverge rather than vary together, the study-defined composites showed little linear association. With no subgroup solution retained, H1c (whether coupling differed between subgroups) could not be evaluated.

### Combined Burden, Balance Between Systems, and Clinical Correlates

Curvature terms did not improve fit for any outcome (all p ≥ .39; ΔR^2^ ≤ .005), so associations are summarized by the concordance and discordance slopes (Table 2; Figure 2).

**Figure 2.**
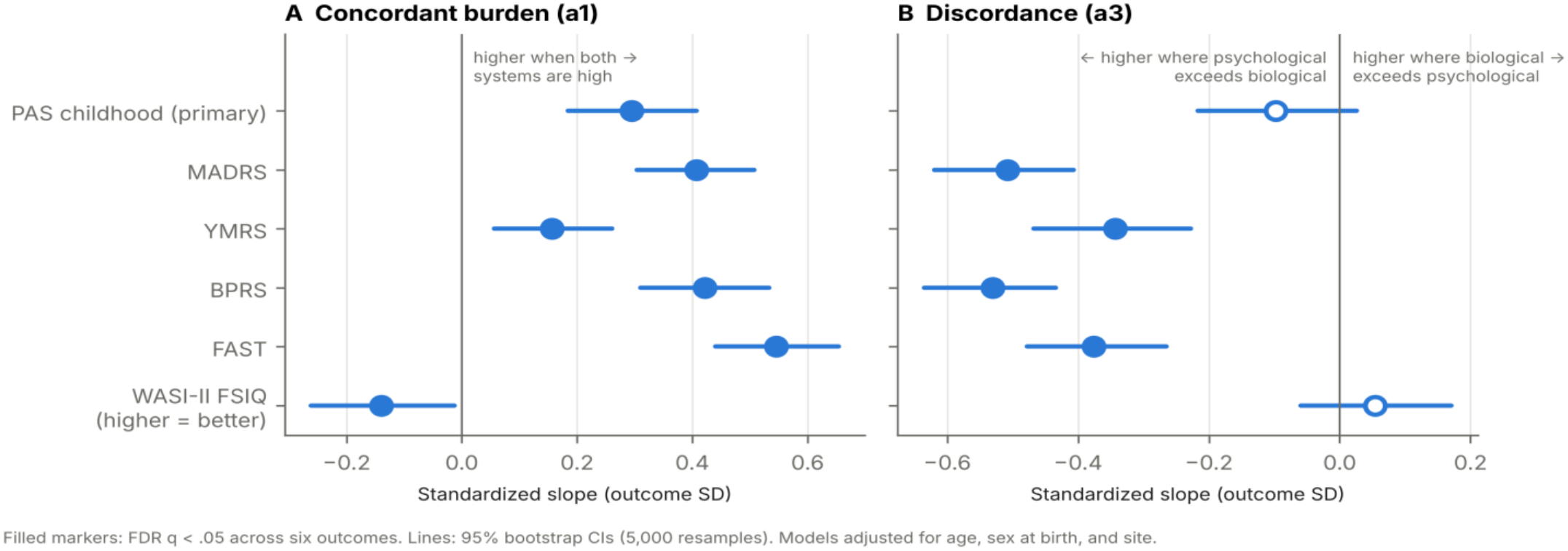
Concordance and discordance slopes from response surface analysis. Note. (A) Slope along the line of concordance (a1): the association between jointly increasing biological and psychological-cognitive burden and each outcome, expressed in outcome standard deviations per unit increase in both standardized burden composites. (B) Slope along the line of discordance (a3): the difference between the linear associations of biological and psychological-cognitive burden with each outcome. Negative values indicate a stronger association with psychological-cognitive burden, whereas positive values indicate a stronger association with biological burden. Points show estimates and lines indicate 95% bootstrap confidence intervals (5,000 resamples); filled points survived Benjamini–Hochberg correction across six outcomes (q < .05). Higher scores indicate poorer status for all outcomes except WASI-II FSIQ. Models were adjusted for age, sex at birth, and site.

**Table 2.** Response surface analysis of biological and psychological-cognitive burden.

| Outcome | n | R<sup>2</sup> | a1, concordance [95% CI] | a3, discordance [95% CI] | a3 q | a2, p | a4, p |
|---|---|---|---|---|---|---|---|
| PAS childhood (primary) | 566 | .063 | 0.29 [0.18, 0.41]* | −0.10 [−0.22, 0.03] | .128 | .744 | .445 |
| MADRS | 572 | .241 | 0.41 [0.30, 0.51]* | −0.51 [−0.62, −0.41]* | < .001 | .379 | .948 |
| YMRS | 572 | .082 | 0.16 [0.06, 0.26]* | −0.34 [−0.47, −0.23]* | < .001 | .364 | .732 |
| BPRS | 568 | .255 | 0.42 [0.31, 0.53]* | −0.53 [−0.64, −0.43]* | < .001 | .251 | .485 |
| FAST | 562 | .245 | 0.55 [0.44, 0.65]* | −0.38 [−0.48, −0.27]* | < .001 | .877 | .368 |
| WASI-II FSIQ | 560 | .055 | −0.14 [−0.26, −0.01]* | 0.05 [−0.06, 0.17] | .374 | .584 | .124 |

Note. Outcomes standardized; coefficients are outcome SD per SD of burden. Models adjusted for age, sex at birth, and site. a1 = slope along the line of concordance (both systems high vs both low); a3 = slope along the line of discordance (negative values: outcome higher where psychological-cognitive burden exceeds biological burden); a2 and a4 = curvature along the respective lines. Confidence intervals from 5,000 bootstrap resamples. q = Benjamini-Hochberg adjusted across six outcomes. Higher scores indicate poorer status for all outcomes except WASI-II FSIQ. \*q < .05.

#### Childhood Adjustment (H2a)

Poorer childhood adjustment was associated with greater combined adult burden (Table 2; Figure 3) and was related to both psychological-cognitive burden (b = 0.20, p < .001) and, independently, biological burden (b = 0.10, p = .019). H2a, which predicted a specific association with psychological-cognitive burden exceeding biological burden, was not supported: the discordance slope was in the predicted direction but did not survive correction, reaching significance only with psychological-cognitive burden restricted to stress and sleep (a3 = −0.14, q = .031; Supplementary Table S5) or after excluding elevated hs-CRP values (a3 = −0.15, q = .024).

**Figure 3.**
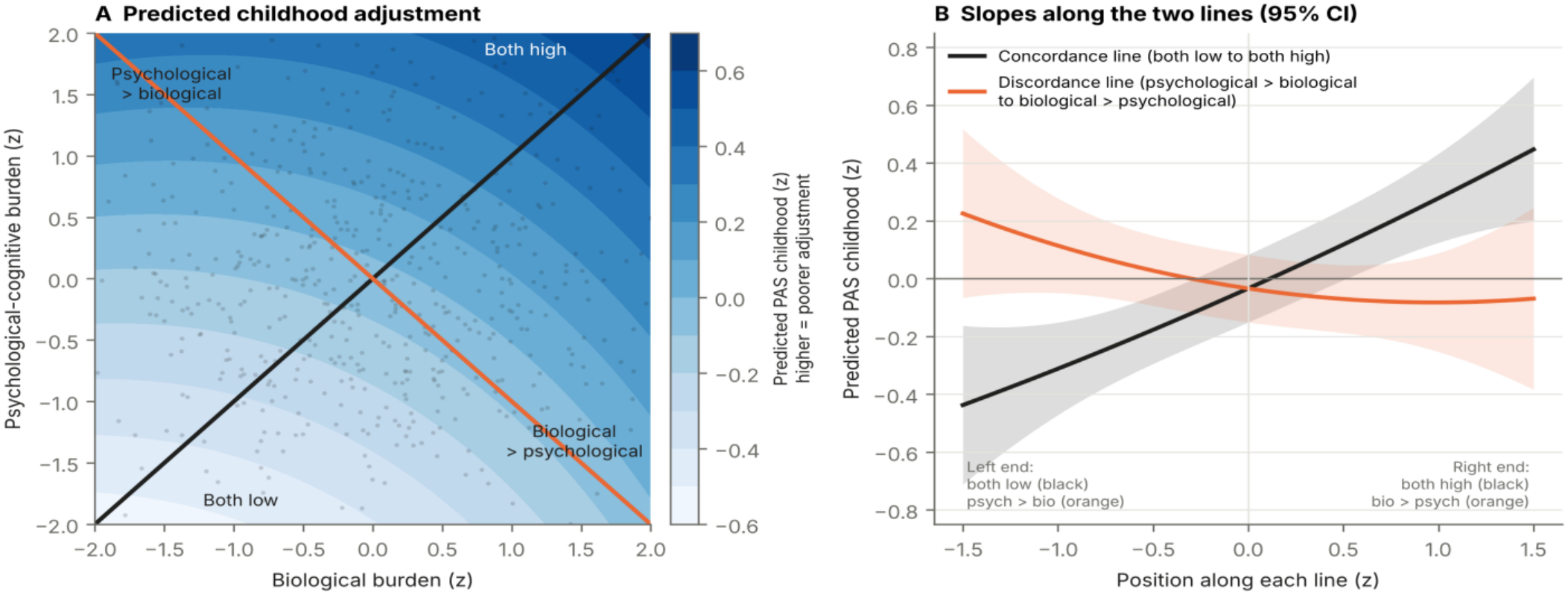
Response surface for childhood premorbid adjustment. Note. (A) Predicted PAS childhood scores (standardized; higher scores indicate poorer adjustment) across combinations of biological and psychological-cognitive burden, at covariate means. Darker shading indicates poorer predicted adjustment. The black line marks concordance, where biological and psychological-cognitive burden are equal; the orange line marks discordance, where one exceeds the other. Grey points show observed participants. (B) Predicted values with 95% confidence bands along each line. Along the concordance line, predicted adjustment worsened as burden increased jointly across systems. Along the discordance line, predicted adjustment was somewhat poorer where psychological-cognitive burden exceeded biological burden, but this association did not survive multiple-comparison correction. The surface rises primarily along the concordance axis, indicating that poorer childhood adjustment was associated with greater joint adult burden rather than a robust difference in the relative contributions of the two systems.

#### Symptoms, Functioning, and IQ (H2b)

Depressive, manic, and general symptoms and functional impairment were associated with psychological-cognitive burden (b = 0.25 to 0.48, all p < .001) but showed little or no independent association with biological burden (b = −0.09 to 0.08). Symptoms and impairment were therefore worse with greater combined burden, and worse still when psychological-cognitive burden predominated (both slopes significant for every measure; Table 2). Lower IQ was associated with greater combined burden but not with the balance between systems. H2b, which predicted different associations for the two forms of burden, was supported for symptoms and functioning but not for IQ. These associations were carried by stress and sleep (a3 = −0.37 to −0.57, all q < .001), whereas cognitive dispersion was unrelated to symptoms and functioning and was associated only with lower IQ (b = −0.13, p = .006), accounting for the IQ association (Supplementary Table S5). Removing the sleep item from the MADRS did not alter the depressive findings.

### Additional Analyses

Of 30 marker-outcome associations, three survived correction (Supplementary Table S3): higher fasting insulin and BMI with greater functional impairment, and higher BMI with poorer childhood adjustment. Only the last survived further adjustment for metabolic medications. Conclusions were unchanged in all sensitivity analyses (medication adjustment, hs-CRP exclusion, multiple imputation, sessions within 30 days, and onset-age exclusions; Supplementary Table S4). Covariate and exploratory analyses are in the Supplement.

## Discussion

Multisystem subgrouping in bipolar disorder rests on two premises: that heterogeneity forms discrete patient groups, and that biological and psychological-cognitive disturbances vary together within individuals. In this predominantly euthymic sample of 615 adults with BD-I, neither premise was supported by the selected measures and analyses. The only subgroup supported by conventional criteria, defined by poor sleep quality and high perceived stress, did not survive correction for skewed distributions, and the two composites were nearly uncorrelated. Symptoms and functional impairment tracked with stress and sleep rather than cognitive dispersion or the selected biological indicators, and poorer childhood adjustment was associated with greater combined adult burden rather than, as hypothesized, selectively greater psychological-cognitive burden.

### Apparent Subtypes Were Not Robust

By conventional criteria, this study would have reported a multisystem subgroup. Yet that subgroup disappeared when sleep scores alone were transformed, even mildly. Its existence therefore depended on the shape of one moderately skewed measure, as simulation work predicts for mixture models applied to non-normal data (Bauer and Curran, 2003; Guerra-Peña and Steinley, 2016). This does not mean that severe sleep disturbance lacks clinical meaning: participants with the most severe sleep problems remain at the high end of the psychological-cognitive dimension, the dimension most strongly tied to symptoms and functioning. Mixture models cannot distinguish a true minority class from a skewed single population, and a transformation that removes skew could equally mask a real subgroup. Yet on untransformed data, a single skewed population still fit better than two subgroups, so the evidence favors continuous variation.

The result is consistent with evidence that psychiatric variation is predominantly continuous (Haslam et al., 2020; Prisciandaro and Tolliver, 2015), that bipolar mixture analyses show limited subgroup separation (Parker et al., 2016), and that apparent psychosis subgroups may represent positions along continuous dimensions (Sperti et al., 2026). Cognitive-inflammatory subgroups in bipolar disorder have been derived using clustering methods that partition data by design (Sæther et al., 2023). The present findings do not rule out subgroups defined by other measures or in samples spanning acute mood states, and selecting indicators a priori (Pan et al., 2026) reduces, but does not remove, dependence on the domains chosen.

A dimensional result also does not contradict the B-SNIP biotypes, which were derived from brain-function measures (Clementz et al., 2022). Categorical and dimensional organization can coexist depending on the level of analysis (Clementz et al., 2024; Meda et al., 2025), as neurocognitive subgroups in bipolar disorder (Burdick et al., 2014; Roux et al., 2017) and domain-dependent latent structure across psychotic disorders (Smucny et al., 2020) illustrate.

### Study-Defined Biological and Psychological-Cognitive Composites Were Weakly Correlated

The near-zero correlation between the study-defined biological and psychological-cognitive composites, together with generally weaker associations between indicators across rather than within these groupings, provides little evidence of a common severity gradient across the selected measures. Prior studies have identified associations among specific inflammatory, metabolic, stress, sleep, and cognitive measures (Jurgens et al., 2023; Long et al., 2024; Yin et al., 2023), but these findings are not directly comparable to correlations between the composites examined here. Meta-analytic evidence suggests generally weak associations between blood-based inflammatory markers and cognitive performance (Morrens et al., 2022), while studies using broader inflammatory panels have identified heterogeneous patterns of immune-cognitive covariation (Sæther et al., 2023). Psychotropic effects on metabolic and thyroid measures (Chan et al., 2025; Vancampfort et al., 2013), differing assessment windows, and the indirect relationship between peripheral markers and neural regulation may also contribute to the weak associations observed among these measures. The weak association between the study-defined composites does not imply that individual biological markers lack clinical relevance: higher fasting insulin and BMI showed modest associations with functional impairment, consistent with the clinical significance of metabolic health in bipolar disorder (Kemp et al., 2010).

### Clinical Expression Tracks with Stress and Sleep

Analyses separating the psychological-cognitive composite into its components showed that stress and sleep carried the associations with symptoms and functional impairment, whereas cognitive dispersion related only to IQ, consistent with a dimension distinct from stress, sleep, and mean cognitive performance (Depp et al., 2012), or with measurement error in a variability-based index.

The stronger associations of stress and sleep with current symptoms and impairment raise the possibility that biological vulnerability and clinical expression are partly separable. This is consistent with Frangou’s (2019) distinction between vulnerability, disease expression, and adaptation, in which biological burden need not translate into clinical impairment, and with the distinction between adaptation to illness and resilience against its onset (Bittner and Holt, 2026). Alternatively, peripheral biomarkers may simply track current clinical state less closely than psychological-cognitive measures; cross-sectional data cannot distinguish these accounts.

### Developmental Antecedents

Poorer childhood adjustment was associated with how much burden adults carried rather than, as hypothesized, with psychological-cognitive burden exceeding biological burden. This association did not depend on participants whose illness began in childhood. It extended to biological burden, including BMI after correction for multiple testing. Premorbid adjustment is distinct from early-life adversity, as good adjustment can coexist with adversity, but the two are related, and in bipolar disorder childhood maltreatment has been linked to poorer cognition partly through inflammation (Majd et al., 2026), one plausible pathway linking early development to adult biological burden. These findings extend evidence on heterogeneous premorbid functioning and its clinical consequences in bipolar disorder (Chan et al., 2019; Gade et al., 2015; Haim et al., 2006) to adult biological and psychological-cognitive burden.

### Clinical and Research Implications

These findings suggest that biological and psychological-cognitive assessments may provide complementary information, although their relative clinical utility requires further evaluation. Self-report scales assessing perceived stress and sleep quality showed stronger cross-sectional associations with current mood symptoms and functional impairment than the selected biological indicators. These differences may partly reflect overlap among the constructs assessed, rather than indicating greater clinical utility of the psychological-cognitive measures. Prior research has also linked stress and sleep disturbances to relapse and recurrence (Cohen et al., 2004; Tonon et al., 2024). Metabolic assessment remains important given the metabolic effects of psychotropic treatment (Chan et al., 2025; Vancampfort et al., 2013). Developmental history may add information about adult burden, although its prognostic utility requires prospective validation.

For research, person-centered approaches should establish distributional robustness and compare categorical with continuous models before interpreting profiles as distinct patient populations (Bauer and Curran, 2003; Haslam et al., 2020). Within the BD^2^ Integrated Network, future longitudinal assessments can test whether multisystem burden and discordance predict recurrence and functional trajectories, and whether lower psychological-cognitive burden predicts better outcomes among people with similar biological burden. Prospective studies of offspring at familial risk and youth before illness onset could establish when cross-system divergence emerges.

## Limitations

Several limitations qualify these findings. The cross-sectional design precludes causal or temporal inference, and retrospective childhood ratings may be affected by recall bias or current functioning. Latent structure depends on the measures examined: the biological panel included single-visit blood-based measures and BMI, with inflammation indexed by hs-CRP alone; cognitive dispersion captures only one aspect of cognition; and the composites weighted heterogeneous processes equally. Measurement error and differing assessment windows may have attenuated cross-system associations, so weak coupling does not establish independence between the underlying systems. Fasting insulin was unavailable for nearly one-third of participants, and insulin resistance could not be estimated without fasting glucose. Psychotropic effects on biological and cognitive measures cannot be separated from illness-related processes, and conceptual overlap among stress, sleep, and mood may have inflated their associations with symptoms and functioning. The predominantly euthymic, largely non-Hispanic White sample limits generalizability to acute mood states, other racial or ethnic populations, and the broader bipolar spectrum or related conditions.

## Conclusion

Across the selected inflammatory, metabolic, thyroid, cognitive, stress, and sleep measures examined in this predominantly euthymic sample, we did not identify robust multisystem subtypes, and the study-defined biological and psychological-cognitive composites showed little linear association. Current mood symptoms and functional impairment were more closely associated with perceived stress and sleep quality than with the selected biological indicators, while poorer childhood adjustment was associated with greater joint elevation of the two composites. These findings highlight the importance of examining continuous variation alongside potential subgroups and suggest that different biological, psychological, and cognitive measures may provide complementary perspectives on heterogeneity in bipolar disorder. For precision psychiatry, an important next question is how biological vulnerability, illness expression, and adaptation relate within individuals, and whether different combinations of these processes contribute to variation in clinical outcomes.

## Ethics approval and consent to participate

The BD^2^ Integrated Network Longitudinal Cohort Study for Deep Phenotyping in Bipolar Disorder was centrally approved (initial approval March 28, 2024, last amendment June 30, 2025) by BRANY IRB (# BD2IN-LCP-100/BRANY File # 23-08-719-Master File (CIRB)). All participating clinic sites subsequently ceded. All participants provided written informed consent.

## CRediT authorship contribution statement

Brittany Wolff: Conceptualization, Methodology, Software, Formal analysis, Data curation, Visualization, Funding acquisition, Writing - original draft, Writing - review and editing. Fernando S. Goes: Writing - review and editing. Balwinder Singh: Writing - review and editing. Kelly A. Ryan: Writing - review and editing. Lisa T. Eyler: Writing - review and editing. Katherine Narr: Writing - review and editing. Jess G. Fiedorowicz: Writing - review and editing. Michael Gitlin: Writing - review and editing. Artemis Zavaliangos-Petropulu: Writing - review and editing. Fernando Echegaray: Writing - review and editing. Caitlin E. Millett: Writing - review and editing. David J. Miklowitz: Resources, Funding acquisition, Writing - review and editing. Jennifer L. Kruse: Resources, Funding acquisition, Writing - review and editing.

## Declaration of competing interest

Dr. Miklowitz reported receiving research support from the National Institute of Mental Health (NIMH) during the conduct of the study; research grants from the Attias Family Foundation, Max Gray Fund, and Negeen Foundation; and book royalties from Guilford Press and John Wiley and Sons. Dr. Singh has received research grant support from Mayo Clinic, the National Network of Depression Centers (NNDC), and Breakthrough Discoveries for Thriving with Bipolar Disorder (BD^2^). He is a KL2 Mentored Career Development Program scholar, supported by a CTSA grant. The content of this article is solely the responsibility of the authors and does not necessarily represent the official views of the National Institutes of Health. The other authors declare that they have no known competing financial interests or personal relationships that could have appeared to influence the work reported in this paper.

## Funding

This work was supported by the National Institute of Mental Health of the National Institutes of Health (K99 MH142720), and a Brain & Behavior Research Foundation (BBRF) Young Investigator Award (33772). This work was funded by Breakthrough Discoveries for thriving with Bipolar Disorder (BD^2^) and the Baszucki Brain Research Fund. The funders had no role in the analysis or interpretation of the data, the writing of the report, or the decision to submit the article for publication.

## Data and code availability

Data used in this study are available to registered researchers through the BD^2^ Data Platform (https://bd2datarelease.indocpilot.io/). All analysis code is openly available under an MIT license at https://github.com/brittanyjwolff/BD2-BBRF-Paper1-analysis-code and archived at Zenodo (https://doi.org/10.5281/zenodo.24961518). Persistent identifiers for all resources used in this study are listed in the Key Resources Table (Zenodo, https://doi.org/10.5281/zenodo.24961615). The analysis protocol, with dated amendments, is archived at Zenodo (https://doi.org/10.5281/zenodo.24961594).

## Declaration of generative AI and AI-assisted technologies in the manuscript preparation process

During the preparation of this work the authors used Claude (Anthropic) to assist with the code used to produce Figures 1 to 3 under the authors’ direction. After using this tool, the authors reviewed the Figures and take full responsibility for the Figures in the published article.

## Acknowledgements

Data used in the preparation of this article were obtained from the BD^2^ Integrated Network study (Dataset Version: 2.18.58 baseline) sponsored by Breakthrough Discoveries for thriving with Bipolar Disorder (BD^2^; https://ror.org/00z5dw933). To access the data, researchers must register for the BD^2^ Data Platform at https://bd2datarelease.indocpilot.io/. The authors acknowledge the efforts of the BD^2^ Integrated Network Consortium members. The full list of current BD^2^ Integrated Network Consortium members is available here: https://doi.org/10.5281/zenodo.21708193. For up-to-date information on the BD^2^ Integrated Network study, visit bipolardiscoveries.org.

## Appendix A. BD^2^ Integrated Network Consortium Members

The full list of current BD^2^ Integrated Network Consortium members is available at https://doi.org/10.5281/zenodo.21708193.

## Notes

### Clinical Protocols

https://doi.org/10.1186/s40345-025-00399-2

https://doi.org/10.5281/zenodo.24961594

## References

Bauer, D.J., Curran, P.J., 2003. Distributional assumptions of growth mixture models: Implications for overextraction of latent trajectory classes. Psychol. Methods 8, 338–363. 10.1037/1082-989X.8.3.338.

Baxi, E.G., Shanahan, M., Pham, D.L., Beck, V.C., Barcomb, K.M., Nestler, E.J., Frye, M.A., Altimus, C.M., Burdick, K.E., 2025. The Breakthrough Discoveries for Thriving with Bipolar Disorder (BD2) Integrated Network longitudinal cohort protocol. Int. J. Bipolar Disord. 13, 36. 10.1186/s40345-025-00399-2.

Benjamini, Y., Hochberg, Y., 1995. Controlling the false discovery rate: A practical and powerful approach to multiple testing. J. R. Stat. Soc. Ser. B (Methodol.) 57, 289–300. 10.1111/j.2517-6161.1995.tb02031.x.

Bittner, R.A., Holt, D.J., 2026. Understanding resilience in psychosis: An emerging field. Schizophr. Bull. 52, sbag182. 10.1093/schbul/sbag182.

Burdick, K.E., Russo, M., Frangou, S., Mahon, K., Braga, R.J., Shanahan, M., Malhotra, A.K., 2014. Empirical evidence for discrete neurocognitive subgroups in bipolar disorder: Clinical implications. Psychol. Med. 44, 3083–3096. 10.1017/S0033291714000439.

Buysse, D.J., Reynolds III, C.F., Monk, T.H., Berman, S.R., Kupfer, D.J., 1989. The Pittsburgh Sleep Quality Index: A new instrument for psychiatric practice and research. Psychiatry Res. 28, 193–213. 10.1016/0165-1781(89)90047-4.

Cannon-Spoor, H.E., Potkin, S.G., Wyatt, R.J., 1982. Measurement of premorbid adjustment in chronic schizophrenia. Schizophr. Bull. 8, 470–484. 10.1093/schbul/8.3.470.

Chan, C.C., Shanahan, M., Ospina, L.H., Larsen, E.M., Burdick, K.E., 2019. Premorbid adjustment trajectories in schizophrenia and bipolar disorder: A transdiagnostic cluster analysis. Psychiatry Res. 272, 655–662. 10.1016/j.psychres.2018.12.169.

Chan, J.K.N., Solmi, M., Correll, C.U., Man Wong, C.S., Lo, H.K.Y., Lai, F.T.T., Chang, W.C., 2025. Lithium for bipolar disorder and risk of thyroid dysfunction and chronic kidney disease. JAMA Netw. Open 8, e2458608. 10.1001/jamanetworkopen.2024.58608.

Clementz, B.A., Assaf, M., Sweeney, J.A., Gershon, E.S., Keedy, S.K., Hill, S.K., Ivleva, E.I., Tamminga, C.A., McDowell, J.E., Keshavan, M.S., Gibbons, R.D., Carpenter, W.T., Pearlson, G.D., 2024. Categorical and dimensional approaches for psychiatric classification and treatment targeting: Considerations from psychosis Biotypes. Adv. Neurobiol. 40, 685–723. 10.1007/978-3-031-69491-2_23.

Clementz, B.A., Parker, D.A., Trotti, R.L., McDowell, J.E., Keedy, S.K., Keshavan, M.S., Pearlson, G.D., Gershon, E.S., Ivleva, E.I., Huang, L.-Y., Hill, S.K., Sweeney, J.A., Thomas, O., Hudgens-Haney, M., Gibbons, R.D., Tamminga, C.A., 2022. Psychosis Biotypes: Replication and validation from the B-SNIP Consortium. Schizophr. Bull. 48, 56–68. 10.1093/schbul/sbab090.

Cohen, A.N., Hammen, C., Henry, R.M., Daley, S.E., 2004. Effects of stress and social support on recurrence in bipolar disorder. J. Affect. Disord. 82, 143–147. 10.1016/j.jad.2003.10.008.

Cohen, S., Kamarck, T., Mermelstein, R., 1983. A global measure of perceived stress. J. Health Soc. Behav. 24, 385–396. 10.2307/2136404.

Coombes, B.J., Markota, M., Mann, J.J., Colby, C., Stahl, E., Talati, A., Pathak, J., Weissman, M.M., McElroy, S.L., Frye, M.A., Biernacka, J.M., 2020. Dissecting clinical heterogeneity of bipolar disorder using multiple polygenic risk scores. Transl. Psychiatry 10, 314. 10.1038/s41398-020-00996-y.

Depp, C.A., Savla, G.N., de Dios, L.A., Mausbach, B.T., Palmer, B.W., 2012. Affective symptoms and intra-individual variability in the short-term course of cognitive functioning in bipolar disorder. Psychol. Med. 42, 1409–1416. 10.1017/S0033291711002662.

Edwards, J.R., Parry, M.E., 1993. On the use of polynomial regression equations as an alternative to difference scores in organizational research. Acad. Manage. J. 36, 1577–1613. 10.2307/256822.

Frangou, S., 2019. Neuroimaging Markers of Risk, Disease Expression, and Resilience to Bipolar Disorder. Curr. Psychiatry Rep. 21, 52. 10.1007/s11920-019-1039-7.

Frías, Á., Dickstein, D.P., Merranko, J., Gill, M.K., Goldstein, T.R., Goldstein, B.I., Hower, H., Yen, S., Hafeman, D.M., Liao, F., Diler, R., Axelson, D., Strober, M., Hunt, J.I., Ryan, N.D., Keller, M.B., Birmaher, B., 2017. Longitudinal cognitive trajectories and associated clinical variables in youth with bipolar disorder. Bipolar Disord. 19, 273–284. 10.1111/bdi.12510.

Gade, K., Malzahn, D., Anderson-Schmidt, H., Strohmaier, J., Meier, S., Frank, J., Falkai, P.G., Rietschel, M., Schulze, T.G., 2015. Functional outcome in major psychiatric disorders and associated clinical and psychosocial variables: A potential cross-diagnostic phenotype for further genetic investigations? World J. Biol. Psychiatry 16, 237–248. 10.3109/15622975.2014.995221.

Gonzalez, R., Dwivedi, A., Zeitzer, J., Suppes, T., Tohen, M., Forero, A., Alvarado, A., 2022. Chronbiologically-based sub-groups in bipolar I disorder: A latent profile analysis. J. Affect. Disord. 299, 691–697. 10.1016/j.jad.2021.12.010.

Guerra-Peña, K., Steinley, D., 2016. Extracting spurious latent classes in growth mixture modeling with nonnormal errors. Educ. Psychol. Meas. 76, 933–953. 10.1177/0013164416633735.

Haim, R., Rabinowitz, J., Bromet, E., 2006. The relationship of premorbid functioning to illness course in schizophrenia and psychotic mood disorders during two years following first hospitalization. J. Nerv. Ment. Dis. 194, 791–795. 10.1097/01.nmd.0000240158.39929.e3.

Haslam, N., McGrath, M.J., Viechtbauer, W., Kuppens, P., 2020. Dimensions over categories: A meta-analysis of taxometric research. Psychol. Med. 50, 1418–1432. 10.1017/S003329172000183X.

Humberg, S., Nestler, S., Back, M.D., 2019. Response surface analysis in personality and social psychology: Checklist and clarifications for the case of congruence hypotheses. Soc. Psychol. Personal. Sci. 10, 409–419. 10.1177/1948550618757600.

Jurgens, S.M., Prieto, S., Hayes, J.P., 2023. Inflammatory biomarkers link perceived stress with metabolic dysregulation. Brain Behav. Immun. Health 34, 100696. 10.1016/j.bbih.2023.100696.

Kemp, D.E., Gao, K., Chan, P.K., Ganocy, S.J., Findling, R.L., Calabrese, J.R., 2010. Medical comorbidity in bipolar disorder: Relationship between illnesses of the endocrine/metabolic system and treatment outcome. Bipolar Disord. 12, 404–413. 10.1111/j.1399-5618.2010.00823.x.

Long, J.Y., Li, B., Ding, P., Mei, H., Li, Y., 2024. Correlations between multimodal neuroimaging and peripheral inflammation in different subtypes and mood states of bipolar disorder: a systematic review. Int. J. Bipolar Disord. 12, 5. 10.1186/s40345-024-00327-w.

Majd, M., Nicoloro-SantaBarbara, J., Burns, K., De Laney, M., Galante, E.V., Lebovitz, J., Shanahan, M., Burdick, K.E., 2026. Childhood maltreatment and cognitive performance in bipolar disorder: The potential role of inflammation. Acta Psychiatr. Scand. 153, 500–514. 10.1111/acps.70033.

McGrouther, C.C., Rangan, A.V., Di Florio, A., Elman, J.A., Schork, N.J., Kelsoe, J., Bipolar Disorder Working Group of the Psychiatric Genomics Consortium, 2025. Heterogeneity analysis provides evidence for a genetically homogeneous subtype of bipolar-disorder. PLoS One 20, e0314288. 10.1371/journal.pone.0314288.

Meda, S.A., Dykins, M.M., Hill, S.K., Clementz, B.A., Keedy, S.K., McDowell, J.E., Ivleva, E.I., Gershon, E.S., Keshavan, M.S., Tamminga, C., Pearlson, G.D., 2025. Neural fingerprints of data driven cognitive subtypes across the psychosis spectrum: A B-SNIP study. Transl. Psychiatry 15, 224. 10.1038/s41398-025-03422-3.

Montgomery, S.A., Åsberg, M., 1979. A new depression scale designed to be sensitive to change. Br. J. Psychiatry 134, 382–389. 10.1192/bjp.134.4.382.

Morrens, M., Overloop, C., Coppens, V., Loots, E., Van Den Noortgate, M., Vandenameele, S., Leboyer, M., De Picker, L., 2022. The relationship between immune and cognitive dysfunction in mood and psychotic disorder: A systematic review and a meta-analysis. Mol. Psychiatry 27, 3237–3246. 10.1038/s41380-022-01582-y.

Nylund, K.L., Asparouhov, T., Muthén, B.O., 2007. Deciding on the number of classes in latent class analysis and growth mixture modeling: A Monte Carlo simulation study. Struct. Equ. Model. 14, 535–569. 10.1080/10705510701575396.

Overall, J.E., Gorham, D.R., 1962. The Brief Psychiatric Rating Scale. Psychol. Rep. 10, 799–812. 10.2466/pr0.1962.10.3.799.

Pan, D., Qin, S., Brown, W.J., Wojtalik, J., Nixon, C., Lee, B., Umucu, E., 2026. Latent profile analysis of resilience among people with serious mental illness. Psychol. Psychother. 99, 733–750. 10.1111/papt.70055.

Parker, G.B., Graham, R.K., Hadzi-Pavlovic, D., 2016. Are the bipolar disorders best modelled categorically or dimensionally? Acta Psychiatr. Scand. 134, 104–110. 10.1111/acps.12567.

Prisciandaro, J.J., Tolliver, B.K., 2015. Evidence for the continuous latent structure of mania and depression in outpatients with bipolar disorder: Results from the Systematic Treatment Enhancement Program for Bipolar Disorder (STEP-BD). Psychol. Med. 45, 2595–2603. 10.1017/S0033291715000513.

Rosa, A.R., Sánchez-Moreno, J., Martínez-Aran, A., Salamero, M., Torrent, C., Reinares, M., Comes, M., Colom, F., Van Riel, W., Ayuso-Mateos, J.L., Kapczinski, F., Vieta, E., 2007. Validity and reliability of the Functioning Assessment Short Test (FAST) in bipolar disorder. Clin. Pract. Epidemiol. Ment. Health 3, 5. 10.1186/1745-0179-3-5.

Roux, P., Raust, A., Cannavo, A.S., Aubin, V., Aouizerate, B., Azorin, J.M., Bellivier, F., Belzeaux, R., Bougerol, T., Cussac, I., Courtet, P., Etain, B., Gard, S., Job, S., Kahn, J.P., Leboyer, M., Olié, E., FondaMental Advanced Centers of Expertise in Bipolar Disorders (FACE-BD) Collaborators, Henry, C., Passerieux, C., 2017. Cognitive profiles in euthymic patients with bipolar disorders: Results from the FACE-BD cohort. Bipolar Disord. 19, 146–153. 10.1111/bdi.12485.

Sæther, L.S., Ueland, T., Haatveit, B., Maglanoc, L.A., Szabo, A., Djurovic, S., Aukrust, P., Roelfs, D., Mohn, C., Ormerod, M.B.E.G., Lagerberg, T.V., Steen, N.E., Melle, I., Andreassen, O.A., Ueland, T., 2023. Inflammation and cognition in severe mental illness: Patterns of covariation and subgroups. Mol. Psychiatry 28, 1284–1292. 10.1038/s41380-022-01924-w.

Smucny, J., Iosif, A.M., Eaton, N.R., Lesh, T.A., Ragland, J.D., Barch, D.M., Gold, J.M., Strauss, M.E., MacDonald, A.W., Silverstein, S.M., Carter, C.S., 2020. Latent profiles of cognitive control, episodic memory, and visual perception across psychiatric disorders reveal a dimensional structure. Schizophr. Bull. 46, 154–162. 10.1093/schbul/sbz025.

Sperti, L., Pigoni, A., Nosari, G., Enrico, G., Torrente, Y., Brambilla, P., Delvecchio, G., 2026. Dissecting first-episode psychosis heterogeneity with clustering analyses: A systematic review. Neurosci. Biobehav. Rev. 189, 106836. 10.1016/j.neubiorev.2026.106836.

Tonon, A.C., Nexha, A., Mendonça da Silva, M., Gomes, F.A., Hidalgo, M.P., Frey, B.N., 2024. Sleep and circadian disruption in bipolar disorders: From psychopathology to digital phenotyping in clinical practice. Psychiatry Clin. Neurosci. 78, 654–666. 10.1111/pcn.13729.

Vancampfort, D., Vansteelandt, K., Correll, C.U., Mitchell, A.J., De Herdt, A., Sienaert, P., Probst, M., De Hert, M., 2013. Metabolic syndrome and metabolic abnormalities in bipolar disorder: A meta-analysis of prevalence rates and moderators. Am. J. Psychiatry 170, 265–274. 10.1176/appi.ajp.2012.12050620.

Yin, J., Gong, R., Zhang, M., Ding, L., Shen, T., Cai, Y., He, S., Peng, D., 2023. Associations between sleep disturbance, inflammatory markers and depressive symptoms: Mediation analyses in a large NHANES community sample. Prog. Neuropsychopharmacol. Biol. Psychiatry 126, 110786. 10.1016/j.pnpbp.2023.110786.

Young, R.C., Biggs, J.T., Ziegler, V.E., Meyer, D.A., 1978. A rating scale for mania: Reliability, validity and sensitivity. Br. J. Psychiatry 133, 429–435. 10.1192/bjp.133.5.429.

