## Supplementary Material for "Evaluating Multisystem Subtypes in Bipolar I Disorder: Evidence from Peripheral Biological and Psychological-Cognitive Measures"

#### Supplementary Methods

##### Supplementary Methods 1. Measurement, Scoring, and Harmonization

**Cognitive battery and scoring.** Cognitive performance was assessed across six $BD^2$ domains: processing speed (category fluency, Trail Making Test Part A, BACS Symbol Coding), attention/vigilance (CPT-I/P), working memory (Letter-Number Sequencing, WMS-III Spatial Span), verbal learning (CVLT-3 Trials 1-5), visual learning (BVMT-R Trials 1-3), and executive functioning (Trail Making Test Part B, Stroop interference) (Benedict, 1997; Delis et al., 2017; Golden, 1978; Keefe et al., 2004; Reitan, 1958; Wechsler, 1997). Scores were standardized against the full baseline $BD^2$ cognitive sample, oriented so higher values indicated better performance, and averaged within domains. Cognitive dispersion was defined a priori as the within-person standard deviation across domain scores; the within-person mean constituted the global cognitive composite used in sensitivity analyses. Both required at least five valid domains ($n = 607$).

**Cognitive dispersion robustness check.** Averaging multiple tasks reduces the variance of multitask domain composites relative to single-task domains; dispersion was therefore recomputed after re-standardizing each domain composite to $M = 0$, $SD = 1$. The re-standardized index ($M = 0.71$, $SD = 0.27$) was nearly identical in rank order to the primary index ($M = 0.66$, $SD = 0.25$; $r = .98$, Spearman $\rho = .98$), with 86.5% of participants remaining in the same quartile. The primary index was retained. Eight participants (1.3%) with fewer than five valid domains were treated as missing. Cognitive dispersion was modestly related to the global cognitive composite ($r = -.18$, $n = 607$) and weakly to WASI-II FSIQ ($r = -.09$, $n = 599$).

**PSQI scoring.** Component scores followed Buysse et al. (1989). Where reported bed and wake times implied time in bed exceeding 16 hours or falling below 3 hours, consistent with a 12-hour clock entry error, times were corrected by 12 hours.

**Premorbid adjustment scoring.** Premorbid adjustment was assessed using the Premorbid Adjustment Scale (PAS; Cannon-Spoor et al., 1982). Period scores were calculated as the sum of item ratings divided by the maximum possible score for rated items (range 0–1; higher indicating poorer adjustment), requiring at least half the items. Childhood adjustment, through age 11, was the prespecified developmental measure.

**Years of education.** Self-reported years were used when consistent with reported educational attainment; otherwise, years were assigned from the highest degree attained (high school, 12; partial college or two-year degree, 14; four-year degree, 16; partial graduate training, 17; graduate degree, 18).

**Medication harmonization.** Baseline concomitant medications were coded into eight classes: antipsychotics, antidepressants, mood stabilizers, stimulants, benzodiazepines/sedative-hypnotics, anticholinergic/antiparkinsonian agents, other psychiatric medications, and nonpsychiatric medications. Free-text entries were classified using the same framework. Coded indicators were cross-checked against free-text current medication fields: medications reported as currently taken but absent from coded records were added, and 34 participants without coded records were coded from free text, yielding medication data for all 615 participants. The concomitant medication form was updated at later visits, so current treatment was defined as medication active at the baseline visit from recorded start and stop dates, with medications started after baseline not counted. Medications reported in the contemporaneous SCID medication fields were counted as current. Lithium was coded separately. Conclusions were unchanged when current treatment was instead defined by the concomitant medication form’s ongoing-treatment indicator. The same held when medication exposure was taken from an independently adjudicated $BD^2$ medication release, in which exposure was defined across the interval between the diagnostic and neurocognitive visits (agreement with the primary coding, $\kappa = 0.86$ to $0.98$ across the classes analyzed). Participants explicitly reporting no medications were classified as unmedicated; absent medication records were treated as missing.

**Additional covariates.** Lifetime alcohol, cannabis, and stimulant use disorders were assessed using the SCID-5-RV. Other covariates included age, sex at birth, race/ethnicity, and current smoking status.

#### Supplementary Methods 2. Biological Indicator Selection and Data Preparation

The candidate biological panel comprised hs-CRP, fasting insulin, BMI, LDL-C, HDL-C, total cholesterol, triglycerides, ApoB, lipoprotein(a), TSH, total triiodothyronine (T3), and free thyroxine (T4). Indicators were screened for range, distribution, missingness, and redundancy without reference to characterization outcomes.

**Lipid selection.** LDL-C and total cholesterol were excluded because of redundancy with ApoB ($r = .88$ and $.86$, respectively). Triglycerides and HDL-C overlapped with insulin and BMI ($|r| = .28$-$.39$), and triglycerides additionally depended on fasting status. Lipoprotein(a) was excluded because 69% of values fell below the reportable range and its concentration is largely genetically determined; ApoA1 was unavailable. ApoB was retained as a measure of atherogenic particle number that was relatively fasting-insensitive and largely independent of insulin and BMI ($r = .11$).

**Insulin.** Nonfasting insulin exceeded fasting insulin by 0.47 log units. Values from 137 participants (135 fasting fewer than eight hours, 2 with unknown fasting status) were set to missing, and 54 participants had no insulin measurement, leaving valid fasting insulin data for 424 participants.

**Thyroid indicators.** TSH values $\leq 0.1$ mIU/L ($n = 13$) or $> 10$ mIU/L ($n = 5$) were set to missing because they suggested thyroid disease or over-replacement; preliminary estimation showed these values generated a separate 2% profile defined by TSH alone. Total T3 covaried more strongly with insulin, BMI, and hs-CRP than with TSH, suggesting nonthyroidal influences. Free T4 was nearly uncorrelated with the other indicators ($|r| \leq .23$) and would have introduced an independent dimension driven by a small number of clinically abnormal values. Neither T3 nor free T4 was retained.

**Inflammation.** hs-CRP values $> 10$ mg/L ($n = 38$), conventionally suggestive of acute inflammation, were retained in primary analyses and excluded in sensitivity analyses.

**Transformations.** Positively skewed hs-CRP, insulin, BMI, and TSH values were log-transformed, and all retained indicators standardized. The final eight indicators were ln hs-CRP, ln fasting insulin, ln BMI, ApoB, ln TSH, cognitive dispersion, PSS-14, and PSQI.

**Missing data.** Of 615 participants, 377 (61.3%) had complete data on all eight indicators used in the profile analysis. Missingness was concentrated in fasting insulin, largely because non-fasting or unknown-fasting observations were excluded by design. Latent profile analysis used full information maximum likelihood (FIML), evaluating each participant’s likelihood over observed indicators under a missing-at-random assumption, without imputation or listwise deletion. One participant had no observed indicators and was excluded, yielding an analytic sample of 614.

Biological burden required at least three of five observed biological indicators, and psychological-cognitive burden required at least two of three psychological-cognitive indicators. Primary response surface models were complete-case analyses of participants with the outcome and both composites observed ($n = 560$-$572$); multiple imputation was used as a sensitivity analysis (Supplementary Methods 5).

#### Supplementary Methods 3. Latent Profile Estimation and Model Comparison

**Rationale.** Initial indicator screening demonstrated weak between-system associations, with all biological–psychological-cognitive indicator correlations $|r| < .15$. Under these conditions, latent profile solutions can show nonparallel patterns by partitioning multidimensional space, even without distinct latent subpopulations. Mixture models can also generate spurious profiles from non-normal indicators despite favorable information criteria or bootstrap likelihood ratio tests (Bauer and Curran, 2003; Guerra-Peña and Steinley, 2016). Categorical structure was therefore evaluated rather than assumed.

**Model estimation.** Models with one to six profiles were estimated by maximum likelihood using the expectation-maximization algorithm. Estimation used 100 random starts, with 20 iterated to convergence. When the best log-likelihood failed to replicate, models were re-estimated using 1,000 random starts, with 100 iterated to convergence. Three variance-covariance parameterizations were evaluated: (1) equal variances and zero covariances, (2) freely estimated variances and zero covariances, and (3) variances and covariances estimated and constrained equal across profiles (Fraley and Raftery, 2002; Meda et al., 2025).

**Model selection.** Profile number and covariance parameterization were evaluated jointly using the Bayesian Information Criterion (BIC), supplemented by sample-size-adjusted BIC, Akaike Information Criterion, entropy, average posterior probabilities, profile size, admissibility, and replication of the best likelihood. Bootstrap likelihood ratio tests used 100 draws for the leading parameterization (Nylund et al., 2007).

**Distributional sensitivity.** The selected multiprofile solution was compared by BIC with a single-population multivariate normal model. Profile enumeration was repeated following rank-based inverse normal transformation of all indicators and, separately, PSQI alone, the most skewed indicator. H1a required a multiprofile solution to outperform the single-population model using both original and normalized indicators. Post hoc, three milder transformations of PSQI (square-root, log1p, and Yeo-Johnson), which preserve the ordering and relative extremity of high scores, were added, and Yeo-Johnson transformation of all eight analysis indicators was also examined. All favored the single-population model ($\Delta$BIC = 6.7 to 7.1 for PSQI alone; 29.4 for all indicators). As a further post hoc analysis, the comparison was made directly on untransformed data. A single-population model in which PSQI followed a Yeo-Johnson transformed-normal distribution was evaluated on the scale of the original indicators by adding the log-Jacobian of the transformation to the log-likelihood, with the transformation parameter estimated by maximum likelihood and counted as a free parameter. Its BIC is therefore directly comparable with that of models fitted to the untransformed indicators. This single skewed population fit better than the two-profile solution ($\Delta$BIC = 36.8) and better than a two-profile model given the same allowance for skew ($\Delta$BIC = 7.1), in which the smaller profile fell from 21.9% to 9.5% of the sample (Supplementary Table S7). Unimodality was examined with Hartigan’s dip test (Hartigan and Hartigan, 1985) and the bimodality coefficient (Pfister et al., 2013) for PSQI, PSS-14, the mean of the two standardized scores, and the linear combination of indicators that best separated the two fitted profiles. Integer-valued scores were jittered uniformly by half a scale point, and the median p value over 200 replicates is reported. None indicated bimodality (dip test $p = .93$ to .99; bimodality coefficients = .38 to .46, below the .555 threshold).

**Cross-system coupling.** Biological burden was computed as the mean of five standardized biological indicators, and psychological-cognitive burden as the mean of three standardized psychological-cognitive indicators, subject to minimum 60% indicator availability in each system. Both composites were re-standardized. H1b compared the between-composite correlation with within-system indicator correlations using bootstrap 95% confidence intervals from 2,000 resamples. H1c required retention of a reproducible profile solution and was otherwise classified as not evaluable. Profile reproducibility and three-step comparisons were not undertaken without a retained categorical solution.

#### Supplementary Methods 4. Response Surface Analysis and Hypothesis Testing

Concordance and discordance were evaluated using polynomial regression with response surface analysis (RSA), which separates overall predictor levels from discrepancies between predictors; it distinguishes concordant burden from relative differences between systems without the interpretive limitations of simple difference scores (Edwards and Parry, 1993; Humberg et al., 2019; Shanock et al., 2010). Each standardized outcome was regressed on biological burden (B), psychological-cognitive burden (P), $B^2$, $B \times P$, and $P^2$, adjusting for age, sex at birth, and site. Four response surface parameters were estimated:

1. $a1 = b1 + b2$: slope along the line of concordance, representing joint increases in B and P.
2. $a2 = b3 + b4 + b5$: curvature along the line of concordance.
3. $a3 = b1 - b2$: slope along the line of discordance, reflecting the difference between the linear coefficients for B and P.
4. $a4 = b3 - b4 + b5$: curvature along the line of discordance.

Bootstrap confidence intervals used 5,000 resamples, and quadratic terms were evaluated jointly using nested F tests.

**H2a. The prespecified** hypothesis required a negative a3 for childhood PAS, significant after false discovery rate correction, indicating poorer childhood adjustment where psychological-cognitive burden exceeded biological burden. PAS was entered as the outcome only because RSA requires the two burden composites as predictors; given the cross-sectional design, no direction of association is implied.

**H2b. MADRS**, YMRS, BPRS, FAST, and WASI-II Full Scale IQ were evaluated for concordant burden and discordance effects. Support was evaluated separately for each outcome, requiring a1 in the hypothesized direction and a significant a3 or a4.

Benjamini–Hochberg correction ($q = .05$; Benjamini and Hochberg, 1995) was applied across six outcomes for each surface parameter. Given potentially overlapping content among the PSQI, PSS, and depressive ratings, the MADRS model was repeated after removing its reduced-sleep item. This check was prespecified to rule out shared item content as an explanation for depressive associations, not to select among results.

#### Supplementary Methods 5. Secondary, Sensitivity, and Covariate Analyses

**Alternative psychological-cognitive indicators.** Prespecified RSA models replaced the combined psychological-cognitive burden composite with either a stress-sleep composite or cognitive dispersion alone, motivated by near-zero correlations between cognitive dispersion and stress/sleep.

**Individual biological markers.** Each biological indicator was tested against each clinical outcome, adjusting for age, sex at birth, site, antipsychotic use, and lithium treatment. False discovery rate correction was applied across 30 tests.

**Aim 1 sensitivity analyses.** Profile analyses were repeated using the global cognitive composite instead of cognitive dispersion and after excluding hs-CRP values >10 mg/L. As a post hoc robustness check, indicators were centered within site before repeating the analyses. Site accounted for little variance in any indicator ($\eta^2 \leq .03$). Pairwise correlations among the eight indicators, added post hoc after co-author review, are reported in Supplementary Table S8.

**Aim 2 sensitivity analyses.** RSA models were repeated with additional adjustment for antipsychotic and lithium use and after excluding hs-CRP >10 mg/L. Missing-data sensitivity was evaluated using multiple imputation by chained equations with 50 imputations, Bayesian ridge regression with posterior sampling, and pooling using Rubin’s rules (Rubin, 1987). This analysis addressed the substantial missingness in fasting insulin, which was unavailable for approximately 31% of participants. As a post hoc check, age at first psychiatric onset was calculated from the PAS onset date and date of birth (available for 614), and RSA models were repeated excluding participants with onset at or before age 11, overlapping the PAS childhood period ($n = 55$), and, separately, before age 13 (n = 98). As a further post hoc check added after co-author review, individual-marker and RSA models were repeated with additional adjustment for current use of metabolic medications: metformin (n = 75), GLP-1 receptor agonists (n = 63), SGLT2 inhibitors (n = 14), and statins (n = 89), with 174 participants (28.3%) taking at least one. Metformin and GLP-1 receptor agonist use were coded as part of medication harmonization, and SGLT2 inhibitor and statin use were coded from the same sources (medications active at the baseline visit and the SCID medication list). These medications are prescribed for elevated insulin, adiposity, and lipids, so this adjustment is conservative for the insulin and BMI associations. As a final post hoc check, the interval between the two baseline sessions was calculated as the median date of the second-session assessments (cognition, PSQI, PSS, and blood collection) minus the date of the clinician symptom ratings (median 18 days, IQR 8 to 35; available for 614). RSA models were repeated in the 433 participants (70.5%) whose sessions were 0 to 30 days apart. Adjusting for the interval in the full sample gave the same conclusions, and the correlation between the burden composites in the restricted sample ($r = .05$, n = 409) was similar to that in the full sample.

**Covariate associations.** Both biological and psychological-cognitive burden composites were regressed on demographic, treatment, and substance-use covariates.

#### Supplementary Methods 6. Exploratory Outcome-Based Resilience Analysis

The resilience analysis was specified after the primary results were known. Following residual-based approaches that define resilience as better-than-expected functioning relative to individual burden, including in psychiatric populations (Borchers et al., 2026; Cahill et al., 2022), standardized FAST scores were regressed on biological burden, MADRS, YMRS, age, sex at birth, and site. Resilience was defined as predicted minus observed FAST, with positive values indicating better functioning than expected conditional on the included predictors. Psychological-cognitive burden was excluded to avoid content overlap with functioning ratings. Childhood PAS was reversed so higher scores indicated better adjustment and then added to the model. Its coefficient represented the association between childhood adjustment and residual functioning, conditional on biological burden, current symptoms, and demographic and site covariates, rather than evidence of a developmental mechanism. A bootstrap 95% confidence interval was calculated using 5,000 resamples. As the expected-functioning model conditions on biological burden and current symptoms, the residual indexes functioning relative to illness-related vulnerability rather than to an external stressor, and should be distinguished from resilience to adversity. It also differs from self-rated resilience, which may overlap with current illness burden (Clougher et al., 2026). Better childhood adjustment was associated with higher residual functioning ($\beta = 0.18$, 95% bootstrap CI [0.11, 0.26], $p < .001$; $\Delta R^2 = .03$; n = 565; expected-functioning model $R^2 = .22$; Supplementary Table S6).

#### Supplementary Results. Individual Marker, Sensitivity, and Covariate Analyses

**Individual biological markers.** Of 30 marker-outcome associations, three survived correction: higher fasting insulin ($\beta = 0.16$, 95% CI 0.06 to 0.25) and higher BMI ($\beta = 0.13$, 95% CI 0.05 to 0.21) were associated with greater functional impairment, and higher BMI was associated with poorer childhood adjustment ($\beta = 0.13$, 95% CI 0.05 to 0.21; all $q = .019$; Supplementary Table S3). After post hoc adjustment for metabolic medications, these estimates were similar ($\beta = 0.14$, 0.11, and 0.14), but only the childhood adjustment association survived correction ($q = .033$).

**Sensitivity analyses.** Conclusions were unchanged after adjustment for antipsychotic and lithium use or for metabolic medications, exclusion of elevated hs-CRP values, multiple imputation, and restriction to sessions within 30 days (Supplementary Table S4). Excluding participants whose onset overlapped the childhood rating period ($n = 55$) or preceded age 13 ($n = 98$) did not alter the childhood findings ($a1 = 0.28$ and $0.29$, both $q < .001$; $a3 = -0.08$ and $-0.10$, both $q \geq .16$).

**Covariate analyses.** Covariates explained little variance in either composite ($R^2 = .04$ and $.05$); only current antidepressant use was associated with greater psychological-cognitive burden ($\beta = 0.21$, 95% CI 0.04 to 0.38).

### Supplementary Table S1. Measures and Analytic Roles

| Domain | Measure | Construct represented | Analytic role |
| --- | --- | --- | --- |
| Inflammation | hs-CRP (ln) | Systemic inflammation | Profile-defining (biological) |
| Metabolic regulation | Fasting insulin (ln) | Insulin/metabolic regulation | Profile-defining (biological) |
| Adiposity | BMI (ln) | Adiposity/metabolic burden | Profile-defining (biological) |
| Lipid regulation | ApoB | Atherogenic lipid burden | Profile-defining (biological) |
| Thyroid regulation | TSH (ln) | Thyroid-axis regulation | Profile-defining (biological) |
| Cognitive organization | Cognitive dispersion | Across-domain intra-individual variability | Profile-defining (psychological-cognitive) |
| Stress | PSS-14 | Perceived stress | Profile-defining (psychological-cognitive) |
| Sleep | PSQI global | Sleep quality/disturbance | Profile-defining (psychological-cognitive) |
| Overall cognition | Global cognitive composite | Overall cognitive performance | Sensitivity |
| Thyroid regulation | Free T4 | Thyroid hormone level | Not retained (see Supplementary Methods) |
| Premorbid development | PAS childhood | Premorbid psychosocial adjustment | Characterization (primary outcome) |
| Affective symptoms | YMRS | Current manic symptom severity | Characterization |
| Affective symptoms | MADRS | Current depressive symptom severity | Characterization |
| General psychopathology | BPRS | Broader psychiatric symptom severity | Characterization |
| Functioning | FAST | Functional impairment | Characterization |
| Intellectual functioning | WASI-II FSIQ | Current intellectual functioning | Characterization |
| Demographics | Age, sex at birth, race/ethnicity, education | Demographic characteristics | Covariate analysis |
| Treatment | Antipsychotic, antidepressant, mood stabilizer, lithium | Treatment characteristics | Covariate and sensitivity analysis |
| Substance use | Lifetime alcohol, cannabis, stimulant use disorder; current smoking | Substance-use characteristics | Covariate analysis |

*Note.* Profile-defining indicators entered the Aim 1 latent profile analysis and formed the biological and psychological-cognitive burden composites. Characterization measures were withheld from all Aim 1 analyses and served as Aim 2 outcomes. ln = natural-log transformed. hs-CRP = high-sensitivity C-reactive protein; BMI = body mass index; ApoB = apolipoprotein B; TSH = thyroid-stimulating hormone; PSS-14 = Perceived Stress Scale; PSQI = Pittsburgh Sleep Quality Index; PAS = Premorbid Adjustment Scale; YMRS = Young Mania Rating Scale; MADRS = Montgomery-Åsberg Depression Rating Scale; BPRS = Brief Psychiatric Rating Scale; FAST = Functioning Assessment Short Test; WASI-II FSIQ = Wechsler Abbreviated Scale of Intelligence, Second Edition, Full Scale IQ.

### Supplementary Table S2. Fit of All Latent Profile Models

| Model | Profiles | Log-likelihood | Parameters | AIC | BIC | aBIC | Entropy | Min. APP | Smallest profile, % (n) | Best LL replicated | Admissible |
| --- | --- | --- | --- | --- | --- | --- | --- | --- | --- | --- | --- |
| EEI | 1 | −6,436.56 | 16 | 12,905.12 | 12,975.84 | 12,925.04 | — | — | 100.0 (614) | 1/1 | Yes |
| EEI | 2 | −6,278.39 | 25 | 12,606.78 | 12,717.28 | 12,637.91 | .67 | .89 | 45.0 (273) | 20/20 | Yes |
| EEI | 3 | −6,237.02 | 34 | 12,542.04 | 12,692.32 | 12,584.38 | .63 | .77 | 22.3 (128) | 14/20 | Yes |
| EEI | 4 | −6,195.34 | 43 | 12,476.67 | 12,666.73 | 12,530.22 | .68 | .81 | 11.6 (62) | 20/20 | Yes |
| EEI | 5 | −6,165.19 | 52 | 12,434.39 | 12,664.23 | 12,499.14 | .70 | .79 | 8.3 (47) | 10/20 | Yes |
| EEI | 6 | −6,143.50 | 61 | 12,408.99 | 12,678.61 | 12,484.95 | .69 | .74 | 7.3 (40) | 11/20 | Yes |
| VVI | 1 | −6,436.56 | 16 | 12,905.12 | 12,975.84 | 12,925.04 | — | — | 100.0 (615) | 1/1 | Yes |
| VVI | 2 | −6,261.11 | 33 | 12,588.21 | 12,734.07 | 12,629.30 | .68 | .90 | 49.8 (300) | 20/20 | Yes |
| VVI | 3 | −6,195.23 | 50 | 12,490.45 | 12,711.45 | 12,552.71 | .67 | .82 | 26.7 (156) | 20/20 | Yes |
| VVI | 4 | −6,153.72 | 67 | 12,441.45 | 12,737.59 | 12,524.88 | .66 | .76 | 15.7 (89) | 4/20 | Yes |
| VVI | 5 | −5,899.67 | 84 | 11,967.35 | 12,338.63 | 12,071.94 | .72 | .78 | 7.4 (43) | 1/100 | No |
| VVI | 6 | −5,871.13 | 101 | 11,944.26 | 12,390.68 | 12,070.03 | .71 | .72 | 7.4 (43) | 1/100 | No |
| EEE | 1 | −6,175.63 | 44 | 12,439.25 | 12,633.73 | 12,494.04 | — | — | 100.0 (615) | 1/1 | Yes |
| EEE | 2 | −6,140.36 | 53 | 12,386.72 | 12,620.98 | 12,452.72 | .76 | .89 | 21.9 (120) | 20/20 | Yes |
| EEE | 3 | −6,119.66 | 62 | 12,363.33 | 12,637.37 | 12,440.53 | .79 | .78 | 6.1 (34) | 7/20 | Yes |
| EEE | 4 | −6,102.72 | 71 | 12,347.44 | 12,661.26 | 12,435.85 | .79 | .75 | 5.5 (30) | 28/100 | Yes |
| EEE | 5 | −6,088.01 | 80 | 12,336.02 | 12,689.62 | 12,435.64 | .81 | .76 | 1.3 (5) | 1/20 | Yes |
| EEE | 6 | −6,075.60 | 89 | 12,329.20 | 12,722.58 | 12,440.02 | .81 | .76 | 1.2 (5) | 2/100 | Yes |

*Note.* N = 614 participants with at least one indicator. Model = covariance parameterization. EEI = equal variances, zero covariances; VVI = variances free across profiles, zero covariances; EEE = equal full covariance matrix. AIC = Akaike information criterion; BIC = Bayesian information criterion; aBIC = sample-size-adjusted BIC; APP = average posterior probability for the assigned profile; LL = log-likelihood. Replication denominators of 100 indicate models re-estimated with 1,000 random starts. The five- and six-profile VVI solutions were inadmissible (variance estimates at the boundary) and were not considered. Smallest profile = size of the smallest profile in that solution. Shared-covariance (EEE) models are summarized in Table 2 of the main text.

#### Supplementary Table S3. Associations of Individual Biological Markers With Developmental, Clinical, Functional, and Intellectual Outcomes

| Outcome | Marker | n | $\beta$ | 95% CI | p | q |
|---|---|---|---|---|---|---|
| PAS childhood | hs-CRP | 571 | 0.04 | [−0.04, 0.13] | .346 | .692 |
| PAS childhood | Fasting insulin | 419 | 0.10 | [0.01, 0.20] | .035 | .189 |
| PAS childhood | BMI | 597 | 0.13* | [0.05, 0.21] | .001 | .019 |
| PAS childhood | ApoB | 571 | −0.01 | [−0.10, 0.07] | .745 | .927 |
| PAS childhood | TSH | 556 | 0.05 | [−0.04, 0.13] | .272 | .690 |
| MADRS | hs-CRP | 577 | −0.06 | [−0.15, 0.02] | .128 | .428 |
| MADRS | Fasting insulin | 424 | −0.02 | [−0.11, 0.08] | .738 | .927 |
| MADRS | BMI | 603 | 0.00 | [−0.09, 0.08] | .907 | .927 |
| MADRS | ApoB | 577 | 0.03 | [−0.05, 0.11] | .482 | .803 |
| MADRS | TSH | 561 | −0.04 | [−0.13, 0.04] | .291 | .690 |
| YMRS | hs-CRP | 577 | −0.07 | [−0.16, 0.01] | .085 | .320 |
| YMRS | Fasting insulin | 424 | −0.10 | [−0.20, −0.01] | .038 | .189 |
| YMRS | BMI | 603 | −0.03 | [−0.11, 0.05] | .482 | .803 |
| YMRS | ApoB | 577 | −0.03 | [−0.11, 0.05] | .457 | .803 |
| YMRS | TSH | 561 | 0.01 | [−0.08, 0.09] | .877 | .927 |
| BPRS | hs-CRP | 573 | −0.05 | [−0.13, 0.04] | .289 | .690 |
| BPRS | Fasting insulin | 422 | 0.00 | [−0.10, 0.09] | .927 | .927 |
| BPRS | BMI | 598 | −0.01 | [−0.10, 0.07] | .723 | .927 |
| BPRS | ApoB | 573 | 0.00 | [−0.08, 0.09] | .914 | .927 |
| BPRS | TSH | 557 | −0.03 | [−0.11, 0.06] | .532 | .840 |
| FAST | hs-CRP | 567 | 0.02 | [−0.07, 0.10] | .714 | .927 |
| FAST | Fasting insulin | 419 | 0.16* | [0.06, 0.25] | .001 | .019 |
| FAST | BMI | 594 | 0.13* | [0.05, 0.21] | .002 | .019 |
| FAST | ApoB | 567 | 0.01 | [−0.08, 0.09] | .885 | .927 |
| FAST | TSH | 551 | 0.01 | [−0.08, 0.09] | .850 | .927 |
| WASI-II FSIQ | hs-CRP | 564 | −0.08 | [−0.17, 0.00] | .057 | .243 |
| WASI-II FSIQ | Fasting insulin | 412 | −0.12 | [−0.22, −0.03] | .012 | .090 |
| WASI-II FSIQ | BMI | 590 | −0.04 | [−0.12, 0.04] | .299 | .690 |
| WASI-II FSIQ | ApoB | 564 | 0.04 | [−0.04, 0.12] | .346 | .692 |
| WASI-II FSIQ | TSH | 548 | 0.02 | [−0.06, 0.10] | .637 | .927 |

*Note.* Each marker (z) was related to each outcome (z) in a separate model adjusted for age, sex at birth, site, and current antipsychotic and lithium use. $\beta$ = standardized coefficient; q = Benjamini-Hochberg false discovery rate adjusted across all 30 tests. Higher scores indicate poorer status for all outcomes except WASI-II FSIQ. hs-CRP, fasting insulin, BMI, and TSH were natural-log transformed. *$q < .05$. After additional post hoc adjustment for metabolic medications (metformin, GLP-1 receptor agonists, SGLT2 inhibitors, and statins), the three associations marked here were: fasting insulin and FAST, $\beta = 0.14$ [0.04, 0.24], $p = .005$, $q = .070$; BMI and FAST, $\beta = 0.11$ [0.02, 0.19], $p = .011$, $q = .107$; BMI and PAS childhood, $\beta = 0.14$ [0.06, 0.22], $p = .001$, $q = .033$.

### Supplementary Table S4. Sensitivity Analyses for Response Surface Models

| Analysis | Outcome | n | a1, concordance [95% CI] | a1 q | a3, discordance [95% CI] | a3 q | a2 p | a4 p |
|---|---|---|---|---|---|---|---|---|
| E1: Adjusted for antipsychotic and lithium use | PAS childhood | 566 | 0.29 [0.18, 0.41]* | < .001 | −0.09 [−0.21, 0.03] | .159 | .750 | .432 |
| | MADRS | 572 | 0.41 [0.30, 0.51]* | < .001 | −0.50 [−0.62, −0.40]* | < .001 | .378 | .964 |
| | YMRS | 572 | 0.16 [0.06, 0.27]* | .006 | −0.34 [−0.46, −0.22]* | < .001 | .339 | .738 |
| | BPRS | 568 | 0.42 [0.31, 0.53]* | < .001 | −0.53 [−0.64, −0.43]* | < .001 | .243 | .497 |
| | FAST | 562 | 0.54 [0.44, 0.65]* | < .001 | −0.38 [−0.48, −0.27]* | < .001 | .909 | .370 |
| | WASI-II FSIQ | 560 | −0.14 [−0.26, −0.01]* | .021 | 0.05 [−0.06, 0.17] | .414 | .613 | .119 |
| E2: hs-CRP > 10 mg/L excluded | PAS childhood | 529 | 0.28 [0.17, 0.40]* | < .001 | −0.15 [−0.27, −0.02]* | .024 | .831 | .850 |
| | MADRS | 534 | 0.42 [0.31, 0.52]* | < .001 | −0.52 [−0.63, −0.42]* | < .001 | .324 | .529 |
| | YMRS | 534 | 0.14 [0.04, 0.25]* | .016 | −0.37 [−0.50, −0.25]* | < .001 | .200 | .407 |
| | BPRS | 530 | 0.42 [0.31, 0.54]* | < .001 | −0.53 [−0.64, −0.43]* | < .001 | .279 | .413 |
| | FAST | 525 | 0.55 [0.44, 0.66]* | < .001 | −0.41 [−0.52, −0.29]* | < .001 | .987 | .763 |
| | WASI-II FSIQ | 524 | −0.12 [−0.25, 0.00]* | .040 | 0.08 [−0.05, 0.20] | .238 | .568 | .266 |
| E3: Multiple imputation (M = 50) | PAS childhood | 615 | 0.28 [0.17, 0.39]* | < .001 | −0.11 [−0.23, 0.01] | .086 | .701 | .269 |
| | MADRS | 615 | 0.40 [0.30, 0.50]* | < .001 | −0.53 [−0.64, −0.43]* | < .001 | .583 | .767 |
| | YMRS | 615 | 0.15 [0.04, 0.25]* | .010 | −0.34 [−0.46, −0.22]* | < .001 | .739 | .999 |
| | BPRS | 615 | 0.40 [0.31, 0.50]* | < .001 | −0.54 [−0.65, −0.44]* | < .001 | .208 | .853 |
| | FAST | 615 | 0.54 [0.44, 0.64]* | < .001 | −0.38 [−0.48, −0.27]* | < .001 | .554 | .479 |
| | WASI-II FSIQ | 615 | −0.14 [−0.25, −0.02]* | .017 | 0.03 [−0.09, 0.15] | .602 | .398 | .132 |
| E4: MADRS without sleep item | MADRS (no sleep item) | 572 | 0.39 [0.28, 0.49]* | < .001 | −0.48 [−0.59, −0.38]* | < .001 | .363 | .908 |
| E5: Onset at or before age 11 excluded (post hoc) | PAS childhood | 513 | 0.28 [0.16, 0.40]* | < .001 | −0.08 [−0.21, 0.05] | .226 | .478 | .515 |
| | MADRS | 518 | 0.40 [0.29, 0.51]* | < .001 | −0.52 [−0.64, −0.42]* | < .001 | .440 | .777 |
| | YMRS | 518 | 0.14 [0.03, 0.25]* | .021 | −0.39 [−0.53, −0.27]* | < .001 | .493 | .480 |
| | BPRS | 514 | 0.43 [0.31, 0.56]* | < .001 | −0.53 [−0.64, −0.42]* | < .001 | .222 | .729 |
| | FAST | 508 | 0.54 [0.43, 0.65]* | < .001 | −0.40 [−0.51, −0.28]* | < .001 | .984 | .239 |
| | WASI-II FSIQ | 508 | −0.13 [−0.26, −0.01]* | .034 | 0.02 [−0.10, 0.14] | .744 | .657 | .063 |
| E6: Onset before age 13 excluded (post hoc) | PAS childhood | 474 | 0.29 [0.15, 0.42]* | < .001 | −0.10 [−0.23, 0.04] | .159 | .546 | .489 |

| Analysis | Outcome | n | a1, concordance [95% CI] | a1 q | a3, discordance [95% CI] | a3 q | a2 p | a4 p |
|---|---|---|---|---|---|---|---|---|
| | MADRS | 479 | 0.41 [0.29, 0.52]* | < .001 | −0.52 [−0.64, −0.41]* | < .001 | .386 | .638 |
| | YMRS | 479 | 0.16 [0.05, 0.27]* | .011 | −0.39 [−0.54, −0.27]* | < .001 | .350 | .583 |
| | BPRS | 475 | 0.44 [0.31, 0.57]* | < .001 | −0.52 [−0.64, −0.41]* | < .001 | .191 | .706 |
| | FAST | 470 | 0.53 [0.41, 0.65]* | < .001 | −0.37 [−0.49, −0.25]* | < .001 | .995 | .340 |
| | WASI-II FSIQ | 470 | −0.16 [−0.30, −0.04]* | .011 | 0.03 [−0.10, 0.16] | .638 | .775 | .144 |
| E7: Adjusted for metabolic medications (post hoc) | PAS childhood | 566 | 0.30 [0.18, 0.41]* | < .001 | −0.10 [−0.22, 0.03] | .125 | .797 | .414 |
| | MADRS | 572 | 0.40 [0.30, 0.50]* | < .001 | −0.51 [−0.62, −0.41]* | < .001 | .410 | .930 |
| | YMRS | 572 | 0.15 [0.04, 0.25]* | .012 | −0.34 [−0.46, −0.23]* | < .001 | .319 | .675 |
| | BPRS | 568 | 0.42 [0.31, 0.53]* | < .001 | −0.53 [−0.63, −0.43]* | < .001 | .289 | .458 |
| | FAST | 562 | 0.52 [0.42, 0.63]* | < .001 | −0.39 [−0.49, −0.28]* | < .001 | .675 | .308 |
| | WASI-II FSIQ | 560 | −0.14 [−0.26, −0.01]* | .022 | 0.06 [−0.06, 0.17] | .354 | .536 | .116 |
| E8: Sessions 0 to 30 days apart (post hoc) | PAS childhood | 407 | 0.35 [0.22, 0.48]* | < .001 | −0.11 [−0.25, 0.04] | .159 | .969 | .111 |
| | MADRS | 409 | 0.43 [0.31, 0.55]* | < .001 | −0.52 [−0.65, −0.40]* | < .001 | .759 | .707 |
| | YMRS | 409 | 0.18 [0.03, 0.33]* | .013 | −0.36 [−0.51, −0.23]* | < .001 | .587 | .889 |
| | BPRS | 406 | 0.45 [0.32, 0.60]* | < .001 | −0.57 [−0.70, −0.46]* | < .001 | .355 | .406 |
| | FAST | 402 | 0.59 [0.46, 0.72]* | < .001 | −0.42 [−0.54, −0.29]* | < .001 | .999 | .893 |
| | WASI-II FSIQ | 400 | −0.22 [−0.37, −0.07]* | .004 | 0.06 [−0.08, 0.20] | .428 | .377 | .093 |

*Note.* Outcomes standardized; coefficients are outcome SD per SD of burden. All models adjusted for age, sex at birth, and site. a1 = slope along the line of concordance; a3 = slope along the line of discordance (negative values: outcome higher where psychological-cognitive burden exceeds biological burden); a2 and a4 = curvature along the respective lines. Confidence intervals for E1, E2, and E4 to E8 are from 5,000 bootstrap resamples; for E3, estimates and standard errors were pooled across 50 imputations by Rubin’s rules and confidence intervals use a normal approximation. q = Benjamini-Hochberg adjusted across outcomes within each analysis. MADRS = Montgomery-Åsberg Depression Rating Scale; hs-CRP = high-sensitivity C-reactive protein. *q < .05. E5 and E6 were post hoc: age at first psychiatric onset was calculated from the PAS onset date and date of birth (available for 614), and participants whose onset overlapped the PAS childhood period (at or before age 11; n = 55) or preceded age 13 (n = 98) were excluded. E7 was also post hoc: models were additionally adjusted for current metformin, GLP-1 receptor agonist, SGLT2 inhibitor, and statin use. E8 was also post hoc: models were restricted to participants whose two baseline sessions were 0 to 30 days apart.

### Supplementary Table S5. Response Surface Models With Psychological-Cognitive Burden Decomposed Into Its Components

| Psychological-cognitive component | Outcome | n | $b_B$ (p) | $b_P$ (p) | a1, concordance [95% CI] | a1 q | a3, discordance [95% CI] | a3 q | a2 p | a4 p |
|---|---|---|---|---|---|---|---|---|---|---|
| Stress-sleep composite | PAS childhood | 546 | 0.10 (.024) | 0.23 (< .001) | 0.33 [0.21, 0.45]* | < .001 | −0.14 [−0.26, −0.02]* | .031 | .711 | .924 |
| | MADRS | 552 | −0.04 (.285) | 0.53 (< .001) | 0.49 [0.40, 0.60]* | < .001 | −0.57 [−0.67, −0.47]* | < .001 | .645 | .820 |
| | YMRS | 552 | −0.08 (.044) | 0.29 (< .001) | 0.20 [0.10, 0.31]* | < .001 | −0.37 [−0.49, −0.26]* | < .001 | .661 | .780 |
| | BPRS | 548 | −0.05 (.193) | 0.52 (< .001) | 0.48 [0.36, 0.58]* | < .001 | −0.57 [−0.67, −0.48]* | < .001 | .153 | .425 |
| | FAST | 546 | 0.09 (.015) | 0.56 (< .001) | 0.65 [0.55, 0.75]* | < .001 | −0.48 [−0.58, −0.37]* | < .001 | .978 | .702 |
| | WASI-II FSIQ | 542 | −0.05 (.236) | −0.05 (.260) | −0.10 [−0.23, 0.02] | .096 | 0.00 [−0.12, 0.12] | .984 | .377 | .111 |
| Cognitive dispersion | PAS childhood | 568 | 0.11 (.008) | 0.02 (.604) | 0.14 [0.01, 0.26] | .081 | 0.09 [−0.05, 0.22] | .297 | .394 | .973 |
| | MADRS | 574 | −0.03 (.501) | 0.00 (.927) | −0.03 [−0.17, 0.10] | .714 | −0.02 [−0.14, 0.09] | .701 | .241 | .496 |
| | YMRS | 574 | −0.07 (.080) | 0.02 (.679) | −0.06 [−0.18, 0.07] | .632 | −0.09 [−0.24, 0.04] | .297 | .648 | .835 |
| | BPRS | 570 | −0.03 (.515) | 0.05 (.318) | 0.02 [−0.10, 0.14] | .767 | −0.07 [−0.21, 0.06] | .297 | .767 | .797 |
| | FAST | 565 | 0.11 (.012) | −0.06 (.220) | 0.05 [−0.08, 0.18] | .632 | 0.16 [0.03, 0.29] | .063 | .588 | .191 |
| | WASI-II FSIQ | 566 | −0.05 (.279) | −0.13 (.006) | −0.17 [−0.29, −0.04]* | .031 | 0.08 [−0.04, 0.20] | .297 | .960 | .641 |

*Note.* Psychological-cognitive burden in the primary models was replaced by a stress-sleep composite (PSS-14 and PSQI) or by cognitive dispersion alone. Outcomes standardized; models adjusted for age, sex at birth, and site. bB and bP = linear coefficients for biological and psychological-cognitive (component) burden; a1 = slope along the line of concordance; a3 = slope along the line of discordance (negative values: outcome higher where the component exceeds biological burden); a2 and a4 = curvature along the respective lines. Confidence intervals from 5,000 bootstrap resamples. q = Benjamini-Hochberg adjusted across six outcomes within each component. Higher scores indicate poorer status for all outcomes except WASI-II FSIQ. *q < .05.

### Supplementary Table S6. Exploratory Outcome-Based Resilience Analysis

#### *Panel A. Expected-functioning model: functional impairment (FAST, z) ($n = 565$, $R^2 = .218$)*

| Predictor | $\beta$ | SE | Test | p |
|---|---|---|---|---|
| Biological burden | 0.12 | .038 | $t(554) = 3.03$ | .003 |
| MADRS | 0.41 | .041 | $t(554) = 10.11$ | $< .001$ |
| YMRS | 0.06 | .041 | $t(554) = 1.46$ | .145 |
| Age | 0.08 | .038 | $t(554) = 2.11$ | .035 |
| Male sex at birth | 0.05 | .079 | $t(554) = 0.59$ | .558 |
| Site (joint test, 5 indicators) | — | — | $F(5, 554) = 1.14$ | .340 |

#### *Panel B. Childhood premorbid adjustment predicting the resilience score*

| Predictor | $\beta$ [95% CI] | SE | Test | p |
|---|---|---|---|---|
| Premorbid adjustment (reversed PAS childhood, z) | 0.18 [0.11, 0.26] | .038 | $t(553) = 4.81$ | $< .001$ |
| $\Delta R^2$ | .031 | — | $F(1, 553) = 23.09$ | $< .001$ |

*Note.* Analysis specified after the analysis plan was frozen and therefore exploratory. The resilience score is the negative residual from the Panel A model, so that positive values indicate better functioning than expected given biological burden, current depressive and manic symptoms, age, sex at birth, and site. Continuous predictors in Panel A are standardized. Panel B reports the coefficient for premorbid adjustment quality (reversed PAS childhood, so that higher values indicate better adjustment) when added to the Panel A model; by the Frisch-Waugh-Lovell theorem, this is identical to regressing the resilience score on premorbid adjustment residualized for the same covariates. The 95% CI is from 5,000 bootstrap resamples. $\Delta R^2$ = variance in functional impairment explained by premorbid adjustment beyond the Panel A predictors. FAST = Functioning Assessment Short Test; MADRS = Montgomery-Åsberg Depression Rating Scale; YMRS = Young Mania Rating Scale; PAS = Premorbid Adjustment Scale. SE = standard error.

### Supplementary Table S7. Direct Comparison of Single-Population and Two-Profile Models on Untransformed Indicators (Post Hoc)

| Model | Log-likelihood | Free parameters | BIC | ΔBIC |
|---|---|---|---|---|
| One normal population | −6,175.6 | 44 | 12,633.7 | 49.5 |
| Two normal profiles (78.1%, 21.9%) | −6,140.4 | 53 | 12,621.0 | 36.8 |
| One population, skewed PSQI | −6,147.7 | 45 | 12,584.2 | 0 (reference) |
| Two profiles, skewed PSQI (90.5%, 9.5%) | −6,122.3 | 54 | 12,591.4 | 7.1 |
| One population, all eight indicators skewed | −6,095.2 | 52 | 12,524.1 | −60.1 |
| One population, skewed PSQI (transformation applied to standardized scores) | −6,151.6 | 45 | 12,592.1 | 7.9 |

*Note.* $n = 614$. All models used the profile-invariant full covariance structure of the selected two-profile solution and are evaluated on the scale of the primary, untransformed indicators, so BIC values are directly comparable (lower is better). Skewed = Yeo-Johnson transformed-normal distribution, with the transformation parameter estimated by maximum likelihood ($\lambda = 0.45$ for PSQI) and counted as a free parameter, and the log-Jacobian of the transformation added to the log-likelihood. PSQI was transformed on its raw score scale, as in the other transformation analyses; applying the transformation to standardized scores gave the same conclusion (final row). ΔBIC = BIC minus that of the single population with skewed PSQI; positive values favor that model. Percentages are estimated profile sizes. Analysis added post hoc after co-author review.

Supplementary Table S8. Pairwise Correlations Among the Eight Indicators (Post Hoc)

| Indicator | 1 | 2 | 3 | 4 | 5 | 6 | 7 | 8 |
| --- | --- | --- | --- | --- | --- | --- | --- | --- |
| 1. hs-CRP | - | 422 | 571 | 573 | 557 | 562 | 556 | 571 |
| 2. Fasting insulin | .34 | - | 419 | 421 | 409 | 414 | 409 | 419 |
| 3. BMI | .56 | .46 | - | 571 | 555 | 588 | 582 | 596 |
| 4. ApoB | .15 | .12 | .11 | - | 555 | 562 | 556 | 571 |
| 5. TSH | .02 | −.06 | .13 | .01 | - | 546 | 540 | 555 |
| 6. Perceived stress (PSS) | −.05 | .07 | .05 | −.01 | .02 | - | 584 | 593 |
| 7. Sleep disturbance (PSQI) | .06 | .09 | .10 | −.01 | −.01 | .47 | - | 586 |
| 8. Cognitive dispersion | −.03 | .03 | .01 | .10 | .05 | −.04 | −.06 | - |

*Note.* Pearson correlations (pairwise-complete) are shown below the diagonal and pairwise n above it. Indicators 1 to 5 are biological and 6 to 8 psychological-cognitive. The 15 correlations between biological and psychological-cognitive indicators ranged from −.05 to .10 (mean $r = .03$). Two were nominally significant (BMI with PSQI, $r = .10$, $p = .014$; ApoB with cognitive dispersion, $r = .10$, $p = .020$), and none after Benjamini-Hochberg correction across the 15 tests (all $q \geq .15$). hs-CRP, fasting insulin, BMI, and TSH were natural-log transformed. Table added post hoc after co-author review.

#### Supplementary References


Bauer, D.J., Curran, P.J., 2003. Distributional assumptions of growth mixture models: Implications for overextraction of latent trajectory classes. Psychol. Methods 8, 338-363. https://doi.org/10.1037/1082-989X.8.3.338.

Benedict, R.H.B., 1997. Brief Visuospatial Memory Test-Revised: Professional Manual. Psychological Assessment Resources, Odessa, FL.

Benjamini, Y., Hochberg, Y., 1995. Controlling the false discovery rate: A practical and powerful approach to multiple testing. J. R. Stat. Soc. Ser. B (Methodol.) 57, 289-300. https://doi.org/10.1111/j.2517-6161.1995.tb02031.x.

Borchers, L.R., Antonacci, C., Copeland, W.E., Meaney, M.J., Gotlib, I.H., 2026. Continuous versus grouping approaches to resilience: Predicting mental health following adversity in two longitudinal datasets. JAACAP Open 4, 442-453. https://doi.org/10.1016/j.jaacop.2026.01.002.

Cahill, S., Hager, R., Chandola, T., 2022. The validity of the residuals approach to measuring resilience to adverse childhood experiences. Child Adolesc. Psychiatry Ment. Health 16, 18. https://doi.org/10.1186/s13034-022-00449-y.

Cannon-Spoor, H.E., Potkin, S.G., Wyatt, R.J., 1982. Measurement of premorbid adjustment in chronic schizophrenia. Schizophr. Bull. 8, 470-484. https://doi.org/10.1093/schbul/8.3.470.

Clougher, D., De Prisco, M., Solé, B., Montejo, L., Serra-Navarro, M., Forte, M.F., Camprodon-Boadas, P., de la Serna, E., Oliva, V., Martin-Parra, S., Sánchez-Moreno, J., Amann, B.L., Garriga, M., Verdolini, N., Ribases, M., Miskowiak, K., Martínez-Aran, A., Vieta, E., Amoretti, S., Torrent, C., 2026. Resilience in bipolar disorder compared to clinical and non-clinical populations: A systematic review and meta-analysis. Acta Psychiatr. Scand. 153, 6-23. https://doi.org/10.1111/acps.70042.

Delis, D.C., Kramer, J.H., Kaplan, E., Ober, B.A., 2017. California Verbal Learning Test, third ed. NCS Pearson, Bloomington, MN.

Edwards, J.R., Parry, M.E., 1993. On the use of polynomial regression equations as an alternative to difference scores in organizational research. Acad. Manage. J. 36, 1577-1613. https://doi.org/10.2307/256822.

Fraley, C., Raftery, A.E., 2002. Model-based clustering, discriminant analysis, and density estimation. J. Am. Stat. Assoc. 97, 611-631. https://doi.org/10.1198/016214502760047131.

Golden, C.J., 1978. Stroop Color and Word Test: A Manual for Clinical and Experimental Uses. Stoelting, Chicago.

Guerra-Peña, K., Steinley, D., 2016. Extracting spurious latent classes in growth mixture modeling with nonnormal errors. Educ. Psychol. Meas. 76, 933-953. https://doi.org/10.1177/0013164416633735.

Hartigan, J.A., Hartigan, P.M., 1985. The dip test of unimodality. Ann. Stat. 13, 70-84. https://doi.org/10.1214/aos/1176346577.

Humberg, S., Nestler, S., Back, M.D., 2019. Response surface analysis in personality and social psychology: Checklist and clarifications for the case of congruence hypotheses. Soc. Psychol. Personal. Sci. 10, 409-419. https://doi.org/10.1177/1948550618757600.

Keefe, R.S.E., Goldberg, T.E., Harvey, P.D., Gold, J.M., Poe, M.P., Coughenour, L., 2004. The Brief Assessment of Cognition in Schizophrenia: Reliability, sensitivity, and comparison with a standard neurocognitive battery. Schizophr. Res. 68, 283-297. https://doi.org/10.1016/j.schres.2003.09.011.

Meda, S.A., Dykins, M.M., Hill, S.K., Clementz, B.A., Keedy, S.K., McDowell, J.E., Ivleva, E.I., Gershon, E.S., Keshavan, M.S., Tamminga, C., Pearlson, G.D., 2025. Neural fingerprints of data driven cognitive subtypes across the psychosis spectrum: A B-SNIP study. Transl. Psychiatry 15, 224. https://doi.org/10.1038/s41398-025-03422-3.

Nylund, K.L., Asparouhov, T., Muthén, B.O., 2007. Deciding on the number of classes in latent class analysis and growth mixture modeling: A Monte Carlo simulation study. Struct. Equ. Model. 14, 535-569. https://doi.org/10.1080/10705510701575396.

Pfister, R., Schwarz, K.A., Janczyk, M., Dale, R., Freeman, J.B., 2013. Good things peak in pairs: A note on the bimodality coefficient. Front. Psychol. 4, 700. https://doi.org/10.3389/fpsyg.2013.00700.

Reitan, R.M., 1958. Validity of the Trail Making Test as an indicator of organic brain damage. Percept. Mot. Skills 8, 271-276. https://doi.org/10.2466/pms.1958.8.3.271.

Rubin, D.B., 1987. Multiple Imputation for Nonresponse in Surveys. Wiley, New York. https://doi.org/10.1002/9780470316696.

Shanock, L.R., Baran, B.E., Gentry, W.A., Pattison, S.C., Heggestad, E.D., 2010. Polynomial regression with response surface analysis: A powerful approach for examining moderation and overcoming limitations of difference scores. J. Bus. Psychol. 25, 543-554. https://doi.org/10.1007/s10869-010-9183-4.

Wechsler, D., 1997. Wechsler Memory Scale, third ed. The Psychological Corporation, San Antonio, TX.
